# Phase II clinical trial of relatlimab and nivolumab in metastatic uveal melanoma: Patient outcomes and T cell dynamics at single-cell resolution

**DOI:** 10.64898/2026.12.17.26370148

**Authors:** James J. Dollar, Christina L. Decatur, Leonel Hernandez-Aya, Lynn Feun, Jeanelle King, Jani Huuhtanen, Sebastian Salazar, Natalie C. Cetta, Anthony Cruz, Michael A. Durante, Edda Bisbal-Loubriel, Christina Estevez, Isildinha M. Reis, Satu Mustjoki, Zelia M. Correa, J. William Harbour, Jose Lutzky

## Abstract

**Background:** Uveal melanoma (UM) frequently metastasizes and is refractory to immune checkpoint blockade. Our previous studies identified LAG3 as the predominant checkpoint molecule expressed on UM-infiltrating CD8^+^ T cells. To further investigate this inadequately investigated immunoregulatory pathway, we conducted a phase II trial of the LAG-3 inhibitor relatlimab plus the PD-1 inhibitor nivolumab in metastatic UM and performed longitudinal single-cell and immune-repertoire profiling to define T cell dynamics associated with clinical activity.

**Methods:** Twenty-seven patients with immune checkpoint inhibitor-naïve metastatic UM received relatlimab plus nivolumab (NCT04552223). Peripheral blood was collected longitudinally before and during treatment and at response, progression, or end of treatment. Circulating T cells underwent single-cell RNA sequencing with paired TCRα/β sequencing, complemented by bulk TCR and B cell receptor sequencing. T cell states, repertoire dynamics, clonality, and predicted TCR epitope specificities were evaluated in relation to clinical outcomes. Results: Among 26 patients in the primary efficacy population, 2 had a partial response (7.7%) and 11 had stable disease, yielding a disease control rate of 50.0%. One treated patient died before assessment. Among all 27 treated patients, objective response and disease control rates were 7.4% and 48.1%, respectively. Median progression-free and overall survival were 2.4 and 12.0 months, respectively. Single-cell profiling characterized 438,687 circulating T cells from 53 samples. Putative melanoma-reactive T cells were detected in baseline samples from 25 patients. Partial response was associated with higher baseline circulating CD8^+^ T cell abundance, enrichment of exhausted CD8^+^ T cell states, and subsequent remodeling of CD8^+^ T cell states and TCR repertoires. TCR sequencing revealed treatment-associated repertoire remodeling, including the expansion of clonotypes that were not initially dominant. Predicted melanoma-reactive T cells exhibited response-associated transcriptional features, whereas LAG3, PDCD1, and HAVCR2 expression increased in circulating CD8^+^ T cells from patients with a PR at the EOT.

**Conclusions:** Nivolumab-relatlimab demonstrated limited clinical activity and did not meet the prespecified efficacy criterion in metastatic UM. LAG-3/PD-1 blockade was associated with dynamic remodeling of circulating T cell states and TCR repertoires rather than a single static immune feature. These findings support engagement of pre-existing antitumor T cell populations and identify candidate immune features for prospective validation.

**What is already known on this topic:** Immune checkpoint inhibitors have limited efficacy in metastatic uveal melanoma, and the circulating immune features associated with response to LAG-3/PD-1 blockade remain poorly characterized. Although single-cell studies in cutaneous melanoma have demonstrated treatment-associated immune-cell and TCR repertoire remodeling, these T cell dynamics remain poorly characterized in metastatic uveal melanoma.

**What this study adds:** Putative melanoma-reactive T cells were detected in circulation before treatment in 25/26 patients. Their presence, along with treatment-associated TCR repertoire expansion in patients with progressive disease and stable disease, indicates that predicted antigen specificity and clonal expansion alone are insufficient to establish effective tumor control. Additionally, exploratory analysis implicated increased richness of delta-gamma T cells as associated with stable disease and increased progression-free survival.

**How this study might affect research, practice, or policy:** Relatlimab plus nivolumab demonstrated limited clinical activity and did not meet the prespecified criterion for further investigation under the trial design. Correlative study identified candidate immune features for prospective investigation as biomarkers of response, resistance, and treatment-related toxicity in metastatic UM, but require validation in larger cohorts before these features can guide treatment selection or monitoring.

**GRAPHICAL ABSTRACT:** 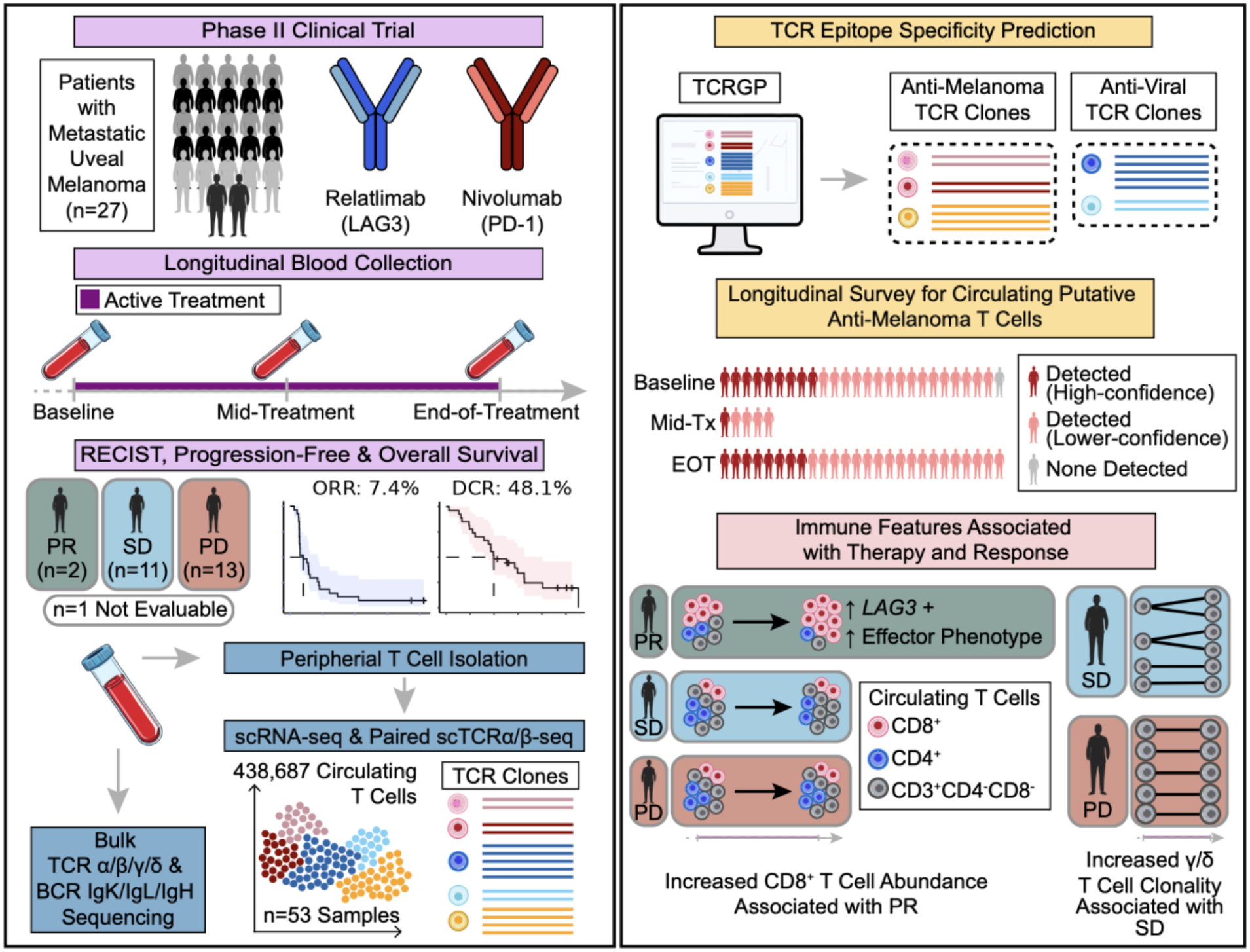

## BACKGROUND

Uveal melanoma (UM) is the most common primary intraocular malignancy in adults and frequently progresses to intractable metastatic disease [1]. The T-cell engager tebentafusp has been recently approved for patients with metastatic disease, based on prolongation of survival demonstrated in a phase 3 randomized trial with investigator’s choice as a comparator. Unfortunately, this treatment is appropriate for the minority of patients that are HLA-A2:01 positive. Moreover, the survival curve does not plateau and most patients relapse. Although immune checkpoint inhibitors targeting PD-1 and CTLA-4 have transformed the treatment of metastatic cutaneous melanoma, they have shown limited activity in metastatic UM. PD-1 monotherapy produces few objective responses [2], while combined PD-1 and CTLA-4 inhibition yields only modestly higher response rates with limited progression-free survival (PFS) and overall survival (OS) [3]. Despite these disappointing outcomes, the mechanisms underlying resistance to immune checkpoint blockade in UM remain poorly understood and inadequately investigated.

Recent studies from our group and others have shown that PD-1 and CTLA-4 are expressed at relatively low levels on tumor-infiltrating T cells in UM, whereas LAG-3 is more prominently expressed, identifying an alternative checkpoint pathway that may contribute to immune suppression in this disease [4, 5]. These observations provided the rationale for a phase II clinical trial evaluating the LAG-3 inhibitor relatlimab combined with the PD-1 inhibitor nivolumab in 27 patients with immune checkpoint inhibitor–naïve metastatic UM.

A central feature of this trial was the integration of longitudinal single-cell RNA sequencing (scRNA-seq) of circulating T cells to investigate mechanisms of therapeutic response and resistance. We profiled CD3^+^CD4^-^CD8^-^, CD4^+^ and CD8^+^ T cells using scRNA-seq and paired T cell receptor (TCR) α- and β-chain sequencing, together with computational prediction of TCR epitope specificity, at pretreatment baseline (n = 26), during treatment (n = 5) and at response, progression or end of treatment (n = 22). We further performed bulk sequencing of TCR α, β, γ and δ chains and B cell receptor kappa, light, and heavy chains at the same clinical time points.

This integrated longitudinal analysis identified dynamic immune-cell states and repertoire features associated with clinical response, resistance, and immune-related adverse events. By linking clinical outcomes to treatment-induced changes in T cell phenotype and receptor architecture, this study provides new mechanistic insight into the heterogeneous response to LAG-3/PD-1 blockade in metastatic UM and a framework for biomarker-guided immunotherapy.

## METHODS

### Study Design and Participants

This was an open-label, single-arm, phase II clinical trial conducted at the Sylvester Comprehensive Cancer Center of the University of Miami Miller School of Medicine. The trial enrolled 27 patients with biopsy-proven metastatic UM between 7/26/2021 and 4/13/2023. Patients were eligible if they had not received prior treatment with PD-1, CTLA-4, or LAG-3 inhibitors, had measurable disease per RECIST v1.1 criteria, and an ECOG performance status of 0 or 1. Exclusion criteria included active autoimmune disease, prior organ transplantation, and brain metastases. The study employed a Simon two-stage minimax design to evaluate whether the regimen could improve ORR from a historical control of 5% to a target 20%. Setting a one-sided type I error (alpha) of 5% with 80% power, the calculated sample size was 27 evaluable patients, with one interim analysis at the end of the first stage with 13 patients [6]. Under this design, the trial would terminate early for futility if no responses (complete or partial responses) were observed in the first stage. If 1 or more responses were achieved, an additional 14 patients would be enrolled in stage 2, yielding 27 total evaluable patients. The null hypothesis (ORR ≤ 5%) would be rejected, and the regimen considered promising, if ≥4 responses (CR or PR) were achieved among 27 evaluable patients. The protocol designated the modified full analysis set as the main efficacy population, excluding patients withdrawn before the first efficacy measurement. It also specified analyses in all enrolled patients and in the per-protocol set. All patients who received treatment contributed to safety analyses.

### LAG-3/PD-1 Blockade Treatment Protocol

Enrolled patients were treated in the outpatient setting. Nivolumab 480 mg was mixed in the same bag with relatlimab 160 mg and administered intravenously over 60 minutes every 4 weeks until disease progression or intolerable toxicity for up to 24 months. The dosing schedule was based on prior phase I and phase II studies that established the safety and preliminary efficacy of this combination in cutaneous melanoma.

### Endpoints and Assessments

Patient follow-up continued until 07/31/2024, after which data were locked for analysis. The primary endpoint was the objective response rate (ORR), the proportion of patients achieving confirmed complete response (CR) or confirmed partial response (PR) according to RECIST v1.1 criteria. Secondary endpoints included disease control rate (DCR, the proportion of patients with confirmed CR, PR, or stable disease (SD)), progression-free survival (PFS), overall survival (OS), and duration of response (DoR). PFS was defined as the time from the date of enrollment to the date of documented disease progression or death from any cause, with censoring at date last known event-free. OS was defined as the time from the date of enrollment to the date of death or last follow-up. DoR was defined as the time from the date of first documented response (CR or PR) until date of documented progression or death. Adverse events were assessed during each clinic visit.

### Patient Consent

Human tissue samples were obtained with patient informed consent and approval of the Institutional Review Board of the University of Miami.

### Collection of Circulating T Cells

Blood was collected at pre-treatment baseline, at cycle 3 and at the time of response or progression. As a response assessment was planned at cycle 3, in patients who demonstrated progression the cycle 3 sample was also the EOT/progression sample. For collection of circulating T cells, 10ml of peripheral blood was collected intravenously into heparin tubes. Peripheral blood monocytes (PBMCs) were isolated by Ficoll-based density gradient separation, washed three times with PBS, then subjected to fluorescence-activated cell sorting (FACS) using a CD3-specific antibody (PE anti-human CD3 antibody staining Biolegend #344805/#344806) and a viability dye (eBioscience fixable viability dye eflour 780 Staining #65-0865) according to manufacturers’ instructions. Cells were then washed and resuspended.

### Single-Cell RNA Sequencing

Single cell suspensions were counted using a hemocytometer and adjusted to 1000 cells/µl. Samples were run using the Chromium Single Cell 5’ Library & Gel Bead Kit v2 and Chromium Single Cell VDJ Human T Cell Enrichment Kit (10X Genomics) and processed on Chromium Single Cell A Chips (10X Genomics). Following library amplification via thermocycler (Eppendorf), 10X libraries were sequenced using an Illumina NovaSeq S4 platform.

### Single-Cell Analysis

FASTQ files were generated from raw BCL files with the mkfastq command. Raw gene-barcode matrices aligned with the 10X Genomics “GRCh38” human reference (version “2020-A”) were generated with the *CellRanger* (v5.0.0) count command. *Seurat* (v5.1.0) was utilized to log normalize, scale, and cluster samples before doublet identification. *DoubletFinder* (v2.0.4) analysis was conducted on each sample, selecting sample-specific pK’s with a maximum mean-variance normalized bimodality coefficient. All samples were filtered for cells that had more than 500 unique features expressed, greater than 1000 unique molecular identifiers (UMIs), and possessed mitochondrial content less than 10 percent. Samples were integrated using *harmony* (v1.2.1), running UMAP dimensionality reduction and Louvain clustering with the first 25 principal components computed by *harmony*. CD8^+^ T cell population clustering was conducted with the same harmony-based methods, using the first 7 principal components and using 2000 variable features. Violin plots, dot plots, and other scRNA-seq visualizations were generated with *Seurat*, *scCustomize* (v2.1.2), *and dittoSeq* (v1.16.0). Heatmaps were generated with *ComplexHeatmap* (v2.18.0).

### Single Cell Annotation

Using *UCell* [7], we calculated cell-wise gene set signature enrichment scores. Enrichment scores represented a normalized U statistics (ranging from 0-1) calculated from the RNA expression of provided pathway genes and both positive and negative cell markers for the following cell types: CD3^+^CD4^-^CD8^-^ T cells (CD2+, CD3E+, CD3D+), CD4^+^ T cells (CD2+, CD3E+, CD4+, FOXP3-), CD8^+^ T cells (CD2+, CD3E+, CD8A+, CD8B+, CD4-), gamma-delta T cells (CD3E+, TRDC+, CD4-, CD8A-, CD8B-), Tregs (CD3E+, CD3D+, FOXP3+, CTLA4+, CD4+, IL2RA+), UM cells (MLANA+, PMEL+, TYRP1+), B cells (CD19+, CD79A+, MS4A1+), Plasma Cells (CD79A+, JCHAIN+, SDC1+, MZB1+, IGHG1+), Macrophages (CD68+, FCGR1A+, TYROBP+), Monocytes (CD14+, FCGR1A-, CD68-), conventional dendritic cells (LAMP3+, ITGAX+, CD33+, ZBTB46+), plasmacytoid dendritic cells (PTPRC+, IL3RA+, CLEC4C+, JCHAIN+), NK Cells (CD2-, CD3E-, FCGR3A+, KLRF1+, FGFBP2+, IL2RB+, SPON2+, ZNF683+, TYROBP+), and UM cells (MLANA+, PMEL+, TYRP1+). MLANA and PMEL was specified for all cell types besides UM cells. A negative marker weight of 0.75 was specified. Analysis was conducted using a maximum gene rank 4000 before considering a gene essentially not expressed. Ucell annotation was based on max overall score for all included cell types. Lymphocyte populations were subjected to subpopulation identification of CD4+ and CD8+ T cells via reference-based mapping using references from a pan-cancer atlas of tumor-infiltrating T cells [8]. T cell subpopulations were identified using the *FindTransferAnchors* function from Seurat, using 4000 variable features and the first 30 principal components of the log-normalized RNA expression. Relative abundance of each cell type was calculated for each sample using Wilcoxon test to determine significance.

### Differential Gene Expression Analysis

Differential expression was conducted with *FindMarkers* and *FindAllMarkers* from Seurat using Wilcoxon rank-sum test on log-normalized RNA data. A threshold of less than 0.05 for adjust p-value was used for identifying differentially expressed genes (DEGs).

### Pseudobulk Analysis

Before generating pseudobulk counts from RNA counts, the R packages *scatter* (v1.26.1) and *scuttle* (v1.8.4) were used to filter low-quality cells (with *perCellQCMetrics* and *isOutlier* functions) and genes expressed by fewer than 10 cells. Pseudobulk counts were generated by summing RNA counts for each cell type within each sample. Differential expression analysis of pseudobulk samples was conducted with *DESeq2* (v1.38.3), with DEGs identified by a false discovery rate (FDR)-corrected *P* less than 0.05.

### Pathway Enrichment Analysis

All collections from Molecular Signatures Databases (MSigDB) pathway gene sets were used for GSEA, accessed via the *msigdbr* R package (v7.5.1). GSEA was conducted with *clusterProfiler* (v4.6.2) and *fsGSEA* (v1.24.0), providing significant DEGs ranked in descending order according to log2 foldchange. Tree plots, dot plots, gene network plots, and other GSEA plots were generated with the R packages *clusterProfiler*, *DOSE* (v3.24.2), and *enrichplot* (v1.18.3).

### Single Cell TCR Analysis

Human filtered contigs were generated with *CellRanger* (v5.0.0) with 10X Genomics “GRCh38” human VDJ reference (version = “alts-ensembl-7.1.0”). Downstream quality assessment, repertoire characterization, and clonality analysis were conducted with *scRepertoire* (v1.8.0). CD8^+^ T cells were used for TCRGP-based epitope specificity analysis, employing viral and melanoma TCR specificity models as previously described [9], using both high-confidence HLA-restricted and non-restricted predictions. Patients’ HLA genotypes were predicted from baseline scTCR-seq reads using the genotype function from arcasHLA [10 et al 2019]. To compare longitudinal and response-associated dynamics of anti-melanoma T cells, we fitted a generalized linear mixed-effects model (GLMM) with a beta-binomial error distribution and a logit link function excluding mid-treatment time points, using the “glmmTMB” and “betabinomial” function from the *glmmTMB* (v1.1.14) R package.

### Evaluation of Immune Features for Survival and Response Biomarkers

Associations between baseline immune phenotypes and survival outcomes were evaluated using exploratory univariable Cox proportional hazards regression and Kaplan–Meier (KM) analyses. Analyses used baseline samples, with each patient represented by a single baseline observation. Progression-free survival (PFS) and overall survival (OS) were analyzed separately.

For Cox proportional hazards analyses, each baseline immune phenotype was evaluated as a continuous variable in a separate univariable model using the coxph function from the *survival* (v3.8-9) R package. Baseline replicate measurements were averaged for each patient, as necessary. Each biomarker was standardized to a z-score within its analytic cohort. Hazard ratios (HR) and corresponding 95% confidence intervals (CI) represent the relative change in hazard associated with a one standard deviation increase in the baseline measure. Tied event times were handled with Efron’s method. Nominal Cox regression *P* values were adjusted for multiple testing using false discovery rate (FDR) correction for each survival endpoint.

For KM analyses, patients were dichotomized at the median baseline value of each biomarker. Survival distributions between groups were compared using two-sided log-rank tests. These median-split analyses were exploratory, and the resulting log-rank *P* values were interpreted as nominal, without adjustment for multiple comparisons. A *P* value <0.05 was considered statistically significant for these exploratory comparisons. Median cutoff values are reported in the corresponding figure legends.

KM curves were used to visualize PFS and OS according to baseline immune phenotype generated using “Surv” and “survfit” functions from the *survival* R package and “ggsurvplot” function from the *survminer* (v0.5.2) R package. For each biomarker, patients were dichotomized into groups using the median baseline biomarker value as the cutoff. Median cutoff values were reported in the corresponding figure legends. Survival distributions between groups were compared using the log-rank test. All tests were two-sided, with p<0.05 considered nominally statistically significant.

### Bulk VDJ Analysis of TCR and BCR Chains

Fifty-six PBMC samples were submitted to iRepertoire, Inc. (Huntsville, AL, US) from The University of Miami on June 18th, 2024. The Paxgene RNA Extraction with PreAnalytix Kit (SOP-0047) was used to extract RNA from the PBMC samples. High-throughput sequencing of the adaptome in the study samples was conducted using the iR-RepSeq+ service provided by iRepertoire, Inc. Next-generation sequencing libraries were generated in replicate for each of the 56 samples, encompassing the TCR alpha, beta, gamma, and delta chains and the BCR heavy and Kappa Lambda chains. This technology facilitates amplification of the 7 TCR/BCR chains while addressing known sources of errors in AIRR-seq analyses [11]. The sequencing protocol initially uses primer pairs for each V-D-J combination, enabling extension with tags for subsequent global amplification of the 7 TCR/BCR chains. This amplification process is conducted in a single assay, incorporating unique molecular identifiers (UMIs) during the reverse transcription step to distinguish between individual RNA molecules and minimize the impact of PCR duplicates and sequencing errors.

Reverse transcription was performed using Qiagen OneStep RT-PCR mix, followed by selection of first-strand cDNA and removal of remnant primers using SPRIselect bead selection (Beckman Coulter). Subsequently, a second round of binding and extension was carried out with a V-gene primer mix, and SPRIselect beads were employed to purify the first and second-strand synthesis products. Library amplification was achieved using primers specific to communal sites engineered onto the 5′ end of the C- and V-primers employed in the initial synthesis steps. The final constructed library includes Illumina dual index sequencing adapters, a 10-nucleotide UMI, and an 8-nucleotide internal barcode associated with the C gene primer. Amplified libraries were multiplexed and pooled for sequencing on the Illumina NextSeq 1000 platform with three P2 600-cycle kits at iRepertoire Inc. Sequencing raw data was analyzed using the iRmap program [12]. Briefly, sequence reads were de-multiplexed according to Illumina dual indices and barcode sequences. Merged reads were mapped to germline V, D, J, and C reference sequences using an IMGT reference library. CDR3 regions were defined by mapping results and extracted and translated into amino acids. The dataset was condensed by combining UMIs and CDR3 regions to remove incorrect CDR3s introduced by sequencing and amplification. Reads with the same combination of CDR3 and UMI were condensed into one UMI count. The resulting immune receptor sequence data covers the first framework region through the beginning of the constant region, including the CDR3 hypervariable region. Clonality and diversity metrics were determined using amino-acid level sample-summarized clones and the R package, vegan (v2.7-2), and plotted using ggplot2 (v4.0.2)

## RESULTS

### Patient enrollment and cohort summary

A phase II single-arm clinical trial was conducted in which 27 patients with metastatic UM were treated with relatlimab plus nivolumab (**supplemental table S1**). Patients included 12 (44.4%) men and 15 (55.6%) women, with median age 65 years (range, 28-89 years), and median follow-up of 12.0 months (range, 0.7-33.1 months) at the time of final data analysis. Sites of metastatic disease at baseline included liver in 25 (92.6%) patients, 8 (29.6%) of whom had liver-only involvement, and extrahepatic sites in 2 (7.4%) patients. No patients had prior systemic treatment. Thirty patients consented. Three did not start treatment: one had elevated troponin T, one had insurance the institution did not accept, and one opted for a personalized vaccine outside of the trial (**supplemental figure S1**). One treated patient died after one dose before the first assessment. In the primary efficacy population, ORR was 2/26 (7.7%, exact 95% CI 0.9%–25.1%) and DCR was 13/26 (50.0%, 95% CI 29.9%–70.1%). In the full analysis set, the early death counted as a nonresponse, giving an ORR of 2/27 (7.4%) and a DCR of 13/27 (48.1%) (Table 1). The two partial responses lasted 1.8 and 3.5 months. Among the 26 response-evaluable patients, 24 (92.3%) had documented PD at EOT. At the analysis cutoff date of July 31, 2024, 6 of 27 treated patients (22.2%) remained alive, 2 with no PD after 27.9 and 30.2 months of follow-up, and 4 with PD with a median follow-up of 21.8 months (range, 12.8-31.5 months). Median PFS was 2.4 months (95% CI: 1.7-3.7 months), and median overall survival (OS) was 12.0 months (95% CI: 7.3-19.5 months) (figure 1D, E). The safety population included all 27 treated patients (supplemental table S2).

**Figure 1.**
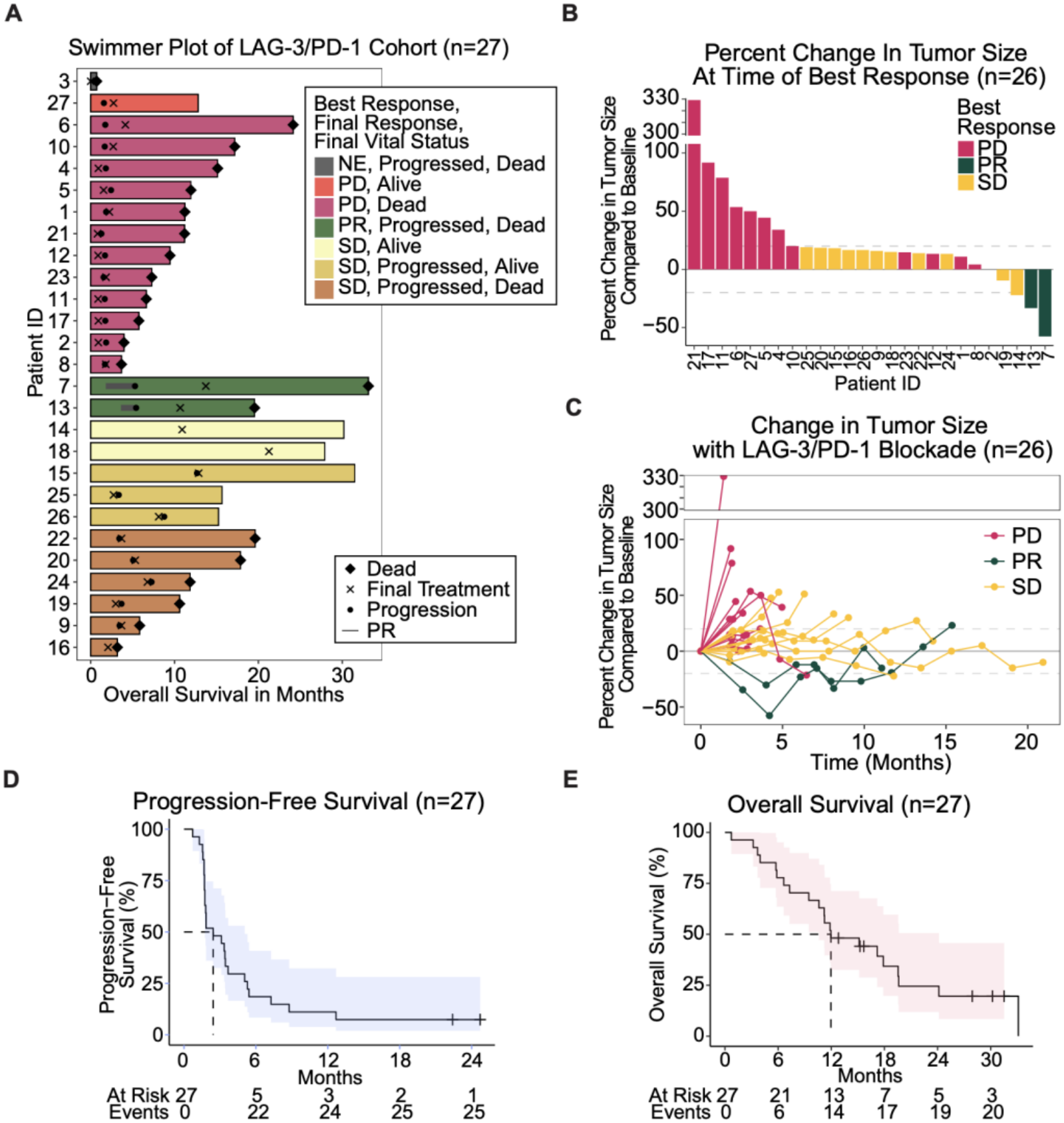
Overview of Phase II Clinical Trial Results. (A) Swimmer plot displaying time of key outcomes over time for all 27 patients. (B) Waterfall plot demonstrating best response assessment with patients grouped by best response. (C) Spider plot depicting the change in tumor target lesions from baseline over time. (D, E), Kaplan-Meier (KM) survival curves for (D) progression-free survival and (E) overall survival of all enrolled patients (n = 27). Panels B and C describe patients with postbaseline measurements. One patient died before the first assessment and is included as a nonresponder in the all-treated ORR (2/27, 7.4%). The primary efficacy analysis included the 26 response-evaluable patients (ORR 2/26, 7.7%)

**Table 1.** Best overall response and clinical activity by analysis population. Rates are reported with exact two-sided 95% confidence intervals.

| **Best Response by RECIST** | **N** | **Primary efficacy (N = 26)** | **All enrolled and treated (N = 27)** |
|---|---|---|---|
| **CR** | **0** | **0.0% (0.0%–13.2%)** | **0.0% (0.0%–12.8%)** |
| **PR** | **2** | **7.7% (0.9%–25.1%)** | **7.4% (0.9%–24.3%)** |
| **SD** | **11** | **42.3% (23.4%–63.1%)** | **40.7% (22.4%–61.2%)** |
| **PD** | **13** | **50.0% (29.9%–70.1%)** | **48.1% (28.7%–68.1%)** |
| **Not evaluable (early death)** | **1** | **Excluded** | **3.7% (0.1%–19.0%)** |
| **ORR (2 PR)** | **2** | **7.7% (0.9%–25.1%)** | **7.4% (0.9%–24.3%)** |
| **DCR (2 PR + 11 SD)** | **13** | **50.0% (29.9%–70.1%)** | **48.1% (28.7%–68.1%)** |

**Abbreviations:** RECIST, Response Evaluation Criteria in Solid Tumors; N, number; 95% CI, 95% Confidence Interval; PR, Partial Response; SD, Stable Disease; PD, Progressive Disease; ORR, Objective Response Rate; DCR, Disease Control Rate.

### Circulating T cell dynamics associated with LAG-3/PD-1 blockade

We characterized 438,687 circulating T cells in 53 blood samples from the 26 evaluable patients using scRNA-seq and VDJ sequencing (**figure 2A** and **supplemental table S3**). T cells clustered predominantly into CD4^+^ and CD8^+^ subtypes with minimal clustering by patient, time point, response to therapy, or cell cycle phase (**figure 2B** and **supplemental figure S2A-E**). We found significant differences in circulating T cell type composition longitudinally among the PD (n = 13), SD (n = 11), and PR (n = 2) cohorts. At baseline, the PR cohort demonstrated significantly decreased abundance of CD3^+^CD4^-^CD8^-^ (*P* = 0.05 and *P* = 0.02, respectively) and CD4^+^ cells (*P* = 0.03 and *P* = 0.02, respectively) and significantly increased abundance of CD8^+^ cells (*P* = 0.05, *P* = 0.02) compared to the SD and PD cohorts (**figure 2C**). At baseline, there was an enrichment of exhausted CD8⁺ T cells (CD8.TEX) in the PR cohort compared to the SD and PD cohorts (*P* = 0.03 and *P* = 0.02, respectively). At EOT, there was a significantly greater reduction of CD8.TEX cells in the PR cohort compared to the SD and PD cohorts (*P =* 0.03 and *P* = 0.02, respectively), as well as an increase in terminally differentiated effector memory CD8⁺ T cells (CD8.TEMRA) in the PR cohort compared to the SD and PD cohorts (*P* = 0.03 and *P* = 0.03, respectively) (**figure 2D**). These findings suggest that high baseline and reduced on-treatment abundance of circulating CD8.TEX cells were associated with PR to LAG-3/PD-1 blockade.

**Figure 2.**
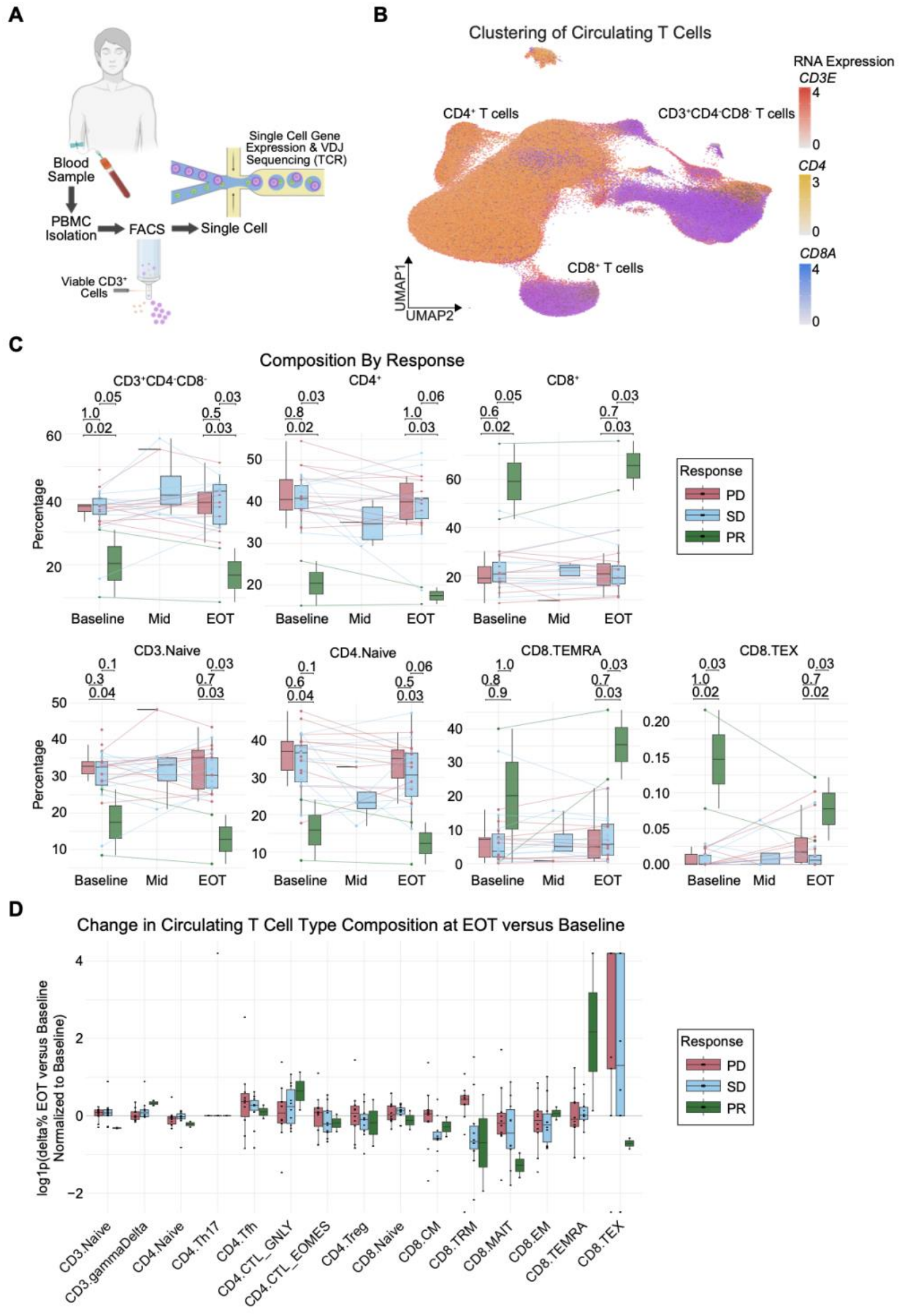
Overview of Phase II Clinical Trial Single Cell Correlatives. (A) Schematic overview of sample collection and processing for single cell RNA sequencing (scRNA-seq). (B) Uniform Manifold Approximation and Projection (UMAP) dimension reduction plot of circulating T cells, with blended colors to depict the expression of *CD3E* (red gradient), *CD4* (yellow gradient), and *CD8A* (blue gradient). (C) Percentage of CD3^+^CD4^-^CD8^-^, CD4^+^, and CD8^+^ T cells relative to all T cells for enrolled patients at baseline (n = 26), mid-treatment (n = 5), and EOT (n = 22). P-value determined by two-tailed Wilcoxon test. (D) Relative change in T cell type abundance at EOT compared to baseline abundance, normalized to baseline abundance (n = 22 patients). Normalized change was log(x+1) transformed. Box plots show the median (center line), interquartile range (box), and whiskers extending to 1.5 times the interquartile range.

### Transcriptomic changes in circulating T cells associated with LAG-3/PD-1 blockade

We performed patient-paired differentially expressed gene (DEG) analysis of circulating CD3^+^CD4^-^ CD8^-^, CD4^+^, and CD8^+^ T cells collected at baseline versus EOT (**supplemental table S4-S5**). The PR and SD cohorts exhibited more extensive transcriptional changes than the PD cohort in all three T cell populations (*P* = 0.006, *P* = 0.01, and *P* = 0.007, respectively; **figure 3A**), reflecting a similar immune transcriptional response LAG-3/PD-1 blockade in cutaneous melanoma [14]. Notably, CD8^+^ T cells accounted for the greatest number of DEGs in the PR cohort, a pattern not observed in the SD or PD cohorts (**figure 3A**), suggesting a particularly prominent CD8^+^ T cell transcriptional response in patients achieving PR. Among CD8^+^ T cell DEGs associated with treatment, several genes implicated in transcriptional regulation and signaling, including *FOS*, *JUN*, *JUNB*, *JUND*, and *DUSP1*, were identified, alongside genes associated with cellular trafficking and homeostasis, including *CXCR4* and *GIMAP7* (**figure 3B-C**). These findings indicate that clinical activity was associated with more extensive treatment-associated transcriptional remodeling, particularly within circulating CD8^+^ T cells in patients achieving PR.

**Figure 3.**
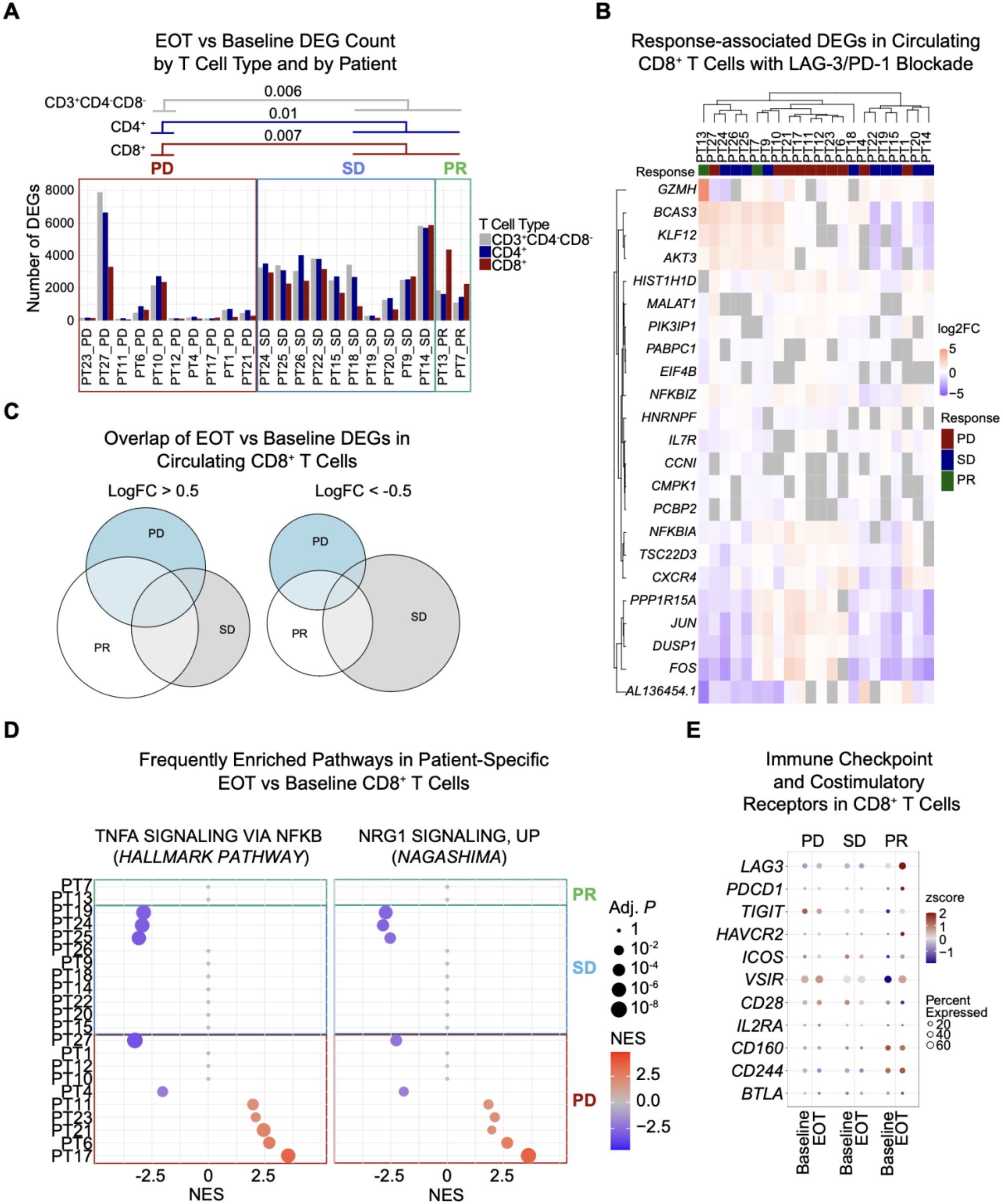
Comparisons of matched EOT versus baseline CD8^+^ T cell samples reveal transcriptional profiles associated with therapy response. (A) Bar plot showing the most frequent differentially expressed genes (DEGs) (adjusted *P*<0.05) in patient-wise differential expression analysis of EOT versus baseline samples in circulating CD8^+^ T cells (n = 22). (B) Clustered heatmap of post-treatment DEGs by patient. Column color annotation indicates treatment response. Non-significant genes are indicated by dark grey. DEGs and patients underwent hierarchical clustering using Ward’s algorithm. (C) Euler plots showing the overlap of DEGs in PR, SD, and PD cohorts, showing significantly upregulated (log_2_ Fold Change > 0.5) DEGs in at least one cohort case (*left*) and downregulated (log_2_ Fold Change < -0.5) in at least one cohort case (*right*). (D) Bubble plot depicting GSEA results for EOT versus baseline samples for circulating CD8^+^ T cells of each patient. The x-axis and dot color represent the normalized enrichment score (NES) for pathways, while dot size is inversely related to the adjusted p-value (−log10*P*). Therapy response for PD, SD, and PR cohorts is indicated by solid orange, blue, and green rectangles. (E) Dot plot showing the expression of immune checkpoint molecules for circulating CD8^+^ T cells, with the left dot indicating baseline values and the right dot representing EOT values, including 26 patients at baseline and 22 patients at EOT, grouped by therapy response.

### Transcriptional signatures in circulating CD8^+^ T cells associated with therapeutic response

Upon further investigation, some of these DEGs demonstrated dysregulation patterns associated with therapy response (**figure 3C**). After LAG-3/PD-1 blockade, CD8^+^ T cells significantly (adjusted *P*<0.05) downregulated *JUN* and *DUSP1* in 90% of SD patients (9/10 and 9/10, respectively) in 50% of PR patients (1/2 and 1/2, respectively), but only in 10-20% of PD patients (1/10 and 2/10, respectively). In fact, post-therapy CD8^+^ T cells significantly upregulated *JUN* and *DUSP1* in 60% of PD patients (6/10 and 6/10, respectively). Notably, *CMPK1* and *IL7R*, genes upregulated in early T cell activation and development [15-18], were significantly downregulated in 100% of PR patients (2/2 and 2/2, respectively) and in 50-60% of SD patients (5/10 and 6/10, respectively), whereas *IL7R* was significantly downregulated in 10% of PD patients (1/10). Moreover, Gene Set Enrichment Analysis (GSEA) identified significant upregulation of TNFα signaling via the NF-κB pathway in circulating CD8^+^ T cells in 50% of PD patients post-treatment (n = 5/10), whereas the same pathway was downregulated in 30% of SD patients (n = 3/10) and 20% of PD patients (n = 2/10) (**figure 3D**).

Pseudobulk analysis of samples at baseline revealed significant DEGs in circulating CD8^+^ T cells associated with better responders (PR cohort) compared to SD and PD cohorts (**supplemental figure S3A-C**). CD8^+^ T cell pseudobulk DEGs in PR versus PD at baseline included significant upregulation of several genes involved in immune signaling or effector function, including *CXCR4*, *STAT1*, *IFNG*, *CD69*, *TOX*, *GZMK*, *ISG15*, *KLRB1* and *CMC1* (adjusted p-value < 0.05). CD8^+^ T cell pseudobulk DEGs in PR versus SD at baseline also included significant upregulation of *KLRB1* and *CMC1*, but no significant DEGs were found for pseudobulk analysis of SD versus PD at baseline for CD8^+^ T cells (nor for CD3^+^CD4^-^CD8^-^, CD4^+^ T cells).

To investigate whether immune checkpoint molecule expression at baseline was associated with therapy response, we performed pseudobulk differential expression analysis of circulating CD8^+^ T cells at pre-treatment baseline and EOT. At baseline, circulating CD8^+^ T cells in the PR cohort compared to the PD cohort significantly upregulated *LAG3* (log2FC = 1.9, adjusted *P* = 0.05), along with the coinhibitory molecule *CD160*, (log2FC = 3.2, adjusted *P* = 0.05) and *CD244*, an immune checkpoint molecule also known as SLAMF4 and 2B4 (log2FC = 3.2, adjusted *P* = 0.05). Furthermore, pseudobulk analysis of baseline samples by therapy response revealed a non-significant increase in *LAG3* expression for the PR cohort compared to both SD (log2FC = 1.7, adjusted *P* = 0.2) (**figure 3E**). Additionally, *PD-1* (encoded by *PDCD1*) and *HAVCR2* expression were non-significantly higher for PR patients compared to SD and PD patients at baseline.

At EOT, *LAG3* was significantly more upregulated in circulating CD8^+^ T cells of PR patients compared to both SD (log2FC = 2.4, adjusted *P* = 0.03) and PD patients (log2FC = 2.5, adjusted *P* = 0.02), contrasting with the observed reduction of CD8.TEX associated with therapy in the PR cohort. Furthermore, at EOT, *PD-1* and *HAVCR2* expression were significantly upregulated in PR patients compared to both SD (log2FC = 2.2 & 3.5, adjusted *P* = 0.03 & 0.001) and PD (log2FC = 2.3 & 2.6, adjusted *P* = 0.02 & 0.02) patients. These findings suggest a positive feedback loop for *LAG3* expression associated with a favorable response to LAG-3/PD-1 blockade, along with reduction of the relative abundance of exhausted CD8^+^ T cells, as evidenced by cellular dynamics analysis. Further evidence of active immune remodeling associated with response is exhibited by pseudobulk analyses of circulating CD8^+^ T cells at EOT in PR patients compared to both SD and PD patients, which showed significant upregulation (with log2FC>1.0, adjusted *P*<0.05) of several additional immunomodulating factors such as *CD160*, *CD244*, *CD274* (also known as PD-L1), and *VSIR* (also known as *VISTA*).

### TCR alpha and beta chain clonal dynamics of circulating T cells after LAG-3/PD-1 blockade

To investigate the TCR repertoire dynamics associated with therapy, we conducted single-cell TCR sequencing (scTCR-seq) of the T cell receptor alpha (TRA) and beta chains (TRB), revealing T cell clonal expansion and molecular features corresponding with LAG-3/PD-1 blockade and therapy response. The most clonally expanded T cells were cytotoxic CD4^+^ and CD8^+^ T cells (**figure 4A**). In patient-paired samples, both PR patients underwent clonal expansion of their TCR repertoire, one of which developed hyperexpanded clones (clones with >10% relative abundance) (**figure 4B**). Notable clonal expansion was also observed for 50% of SD patients (n = 5/10) and for 30% of PD patients (n = 3/10). Upon further interrogation of the PR patient with hyper-expansion of TCR clones, we found the hyperexpanded clones at EOT arose from medium to large-sized clones at baseline rather than from the baseline hyperexpanded clones (**figure 4C**). Simultaneously, the initially hyper-expanded clones at baseline contracted by EOT.

**Figure 4.**
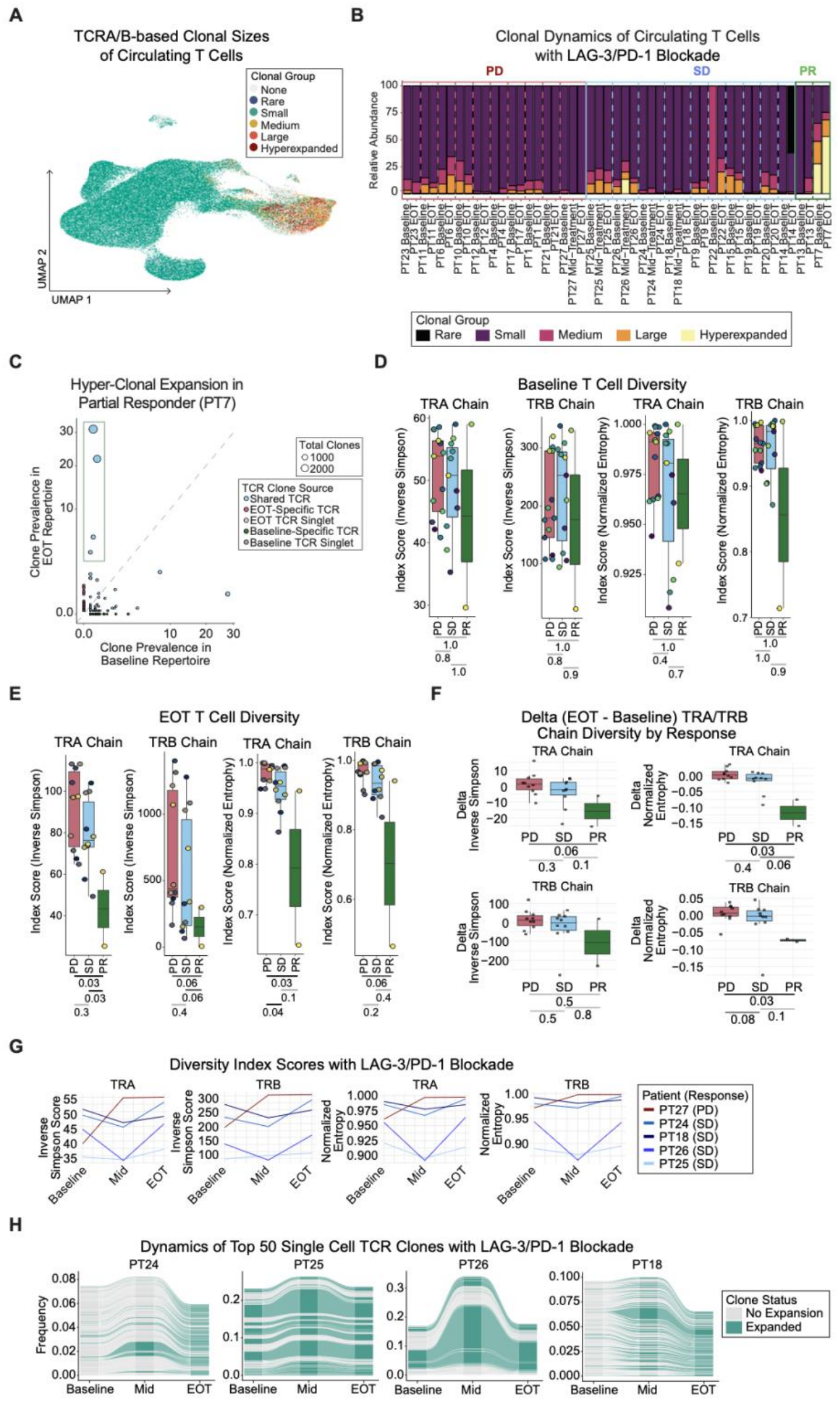
Single-cell TCR repertoire analysis exploring clonal dynamics associated with LAG-3/PD-1 blockade and therapy response. (A) UMAP plot depicting the clonal size of circulating T cells based on the relative abundance of scTCR-seq clones within the total repertoire. (B) Bar plot showing the relative abundance of TCR clones for patient-matched samples, with bar color indicating clonal size. Columns are grouped by patients (dashed rectangles) and by response (red, blue, and green rectangles for PD, SD, and PR cohort samples, respectively). (C) Scatter plot comparing the clone proportion at baseline (x-axis) and at EOT (y-axis) in a PR patient. The green rectangle highlights clones’ hyperexpansion (>10% of TCR repertoire) with treatment. (D, E) Box plot demonstrating various TCR diversity index scores by patient for the TRA and TRB chain of circulating T cells (D) at baseline (n = 26) and (E) at EOT (n = 22). (F) Box plot depicting the change in diversity and clonality scores at EOT minus baseline (delta) for TRA and TRB chains by response group. All box plots show the median (center line), interquartile range (box), and whiskers extending to 1.5 times the interquartile range. Significance determined by two-tailed Wilcoxon test. (G) Line plots for 5 patients with mid-treatment samples showing alterations in TRA and TRB chain diversity metrics from baseline to mid-treatment to EOT time points. SD patients (n = 4) are depicted by blue lines while the PD patient (n = 1) is indicated by the red line. (H) Alluvial plots for each of the SD cohort patients with mid-treatment samples collected (n = 4) and the top 50 most abundant clones for each patient. Strata indicate the clone frequency (y-axis), and the flow connects clones across baseline, mid-treatment, and EOT time points (x-axis). Clonal expansion, indicated by green strata and flow, was called for clones with a frequency greater at EOT versus baseline. The Methods section provides details on the analysis used to generate scTCR-seq and bulk TCR-seq analyses.

To further investigate changes in the TCR repertoire with scTCR-seq, we calculated TCR diversity metrics, including the Shannon, Inverse Simpson, Normalized Entropy, Gini-Simpson, Chao1, and Abundance-based Coverage Estimator (ACE) Indexes for both TRA and TRB chains at both baseline and EOT time points (**figure 4D-E**) (**supplemental figure S4A-D**). At baseline, examination of TCR dynamics associated with therapy response revealed no significant difference in any diversity metrics by response cohort for either TRA or TRB chains (**figure 4D**) (**supplemental figure S4A**, **supplemental figure S4C**). However, at EOT, TCR diversity metrics demonstrated significant differences in the TRA chain according to therapy response (*P*<0.05), while the TRB chain demonstrated similar trends without reaching significance (*P* = 0.06) (**figure 4E, supplemental figure S4B**, **supplemental figure S4D**). Using patient-matched analysis to compare the change in diversity measures from baseline to EOT (delta diversity), we found the most significant differences was between the PR and PD cohorts for both the TRA and TRB chains (**figure 4F, supplemental figure S4E-F**).

To verify these results, we conducted UMI-corrected VDJ sequencing of the TRA and TRB chains from bulk-isolated peripheral immune cells sampled from patients at time points including baseline, during therapy, and EOT. To characterize repertoire dynamics, clones aggregated at the amino-acid level were utilized to calculate TCR clonality, richness, and diversity scores (including Shannon, Simpson, and Inverse Simpson Diversity Indexes) and compared between therapy response cohorts and time points (**supplemental table S6-S7**). At baseline, clonality for the TRA and TRB chains did not significantly differ between cohorts, consistent with scTCR-seq results (**supplemental table S7, supplemental figure S5**). While at EOT, clonality was significantly increased for the PR cohort compared to the SD cohort for both the TRA (*P* = 0.05) and TRB chains (*P* = 0.05), which was also consistent with scTCR-seq findings. Additionally, we found clonality at EOT for the PR versus the PD cohort was significantly increased for the TRA chain (*P* = 0.04) and increased but not significantly for the TRB chain (*P* = 0.07). The clonality of the TRA and TRB chains was not significantly different between SD and PD cohorts at EOT. While TRA and TRB clonality in the PD cohort tended to be lower than that of the PR cohort, paired two-tailed Wilcoxon test indicated that TRA chain clonality of the PD cohort significantly increased at EOT compared to baseline levels (*P* = 0.02).

### TCR alpha and beta chain clonal dynamics of circulating T cells during LAG-3/PD-1 blockade

We also investigated TRA and TRB chain dynamics with scTCR-seq for five samples collected during LAG-3/PD-1 blockade (after at least 2 cycles of treatment) for SD patients (n = 4) and a PD patient (n = 1). All four SD patients demonstrated clonal expansion during mid-treatment with subsequent clonal involution by EOT upon progression to near baseline clonality levels (**figure 4G,H**) (**supplemental figure S4G,H**). These findings imply that LAG-3/PD-1 blockade induces clonal expansion of the TRA and TRB chains for both SD and PR patients with clonal contraction with disease progression. Comparatively, we find LAG-3/PD-1 blockade has less impact on the TRA and TRB chains in PD patients.

To verify these findings, we investigated TRA and TRB chain dynamics using UMI-corrected bulk VDJ sequencing from the same subset of the SD cohort (n = 4 patients). Time points were analyzed at baseline, during treatment, and at EOT, and bulk VDJ analysis revealed significant blockade-associated TCR clonal expansion during treatment, followed by contraction of the TRA and TRB chain repertoires at EOT (**supplemental figure S5A,B; supplemental table S7**). Paired two-tailed Wilcoxon test determined that LAG-3/PD-1 blockade in this subset of the SD cohort demonstrated significantly increased TRA chain clonality during therapy compared to both baseline (*P =* 0.04) and EOT (*P =* 0.04) time points. While we observed significant contraction of the TRA chain repertoires from during therapy to EOT within this subset of the SD cohort, we still found significantly increased clonality at EOT compared to baseline (*P* = 0.04), indicating a sustained effect of LAG-3/PD-1 blockade. For the paired clonality analysis of this SD subset cohort, the TRB chain followed the same trends as the TRA chain during LAG-3/PD-1 blockade, including expansion and contraction of the TRB chain repertoire, but without statistical significance.

### Characterization of anti-melanoma cytotoxic T cells

Leveraging the single-cell resolution of scTCR-seq, we investigated TCR clonal dynamics of cytotoxic T cells, which included all CD8^+^ T cells and cytotoxic subtypes of CD4^+^ T cells (**figure 5A**). The PR cohort exhibited a greater number of newly detected TCR clonotypes following treatment than the SD and PD cohorts (**figure 5B**). Furthermore, TCR clonotypes detected in the PR cohort appeared to expand from smaller clones, suggesting that treatment response may be associated with the recruitment or expansion of less abundant T cell clonotypes rather than the expansion of pre-existing dominant clones (**figure 5C**).

**Figure 5.**
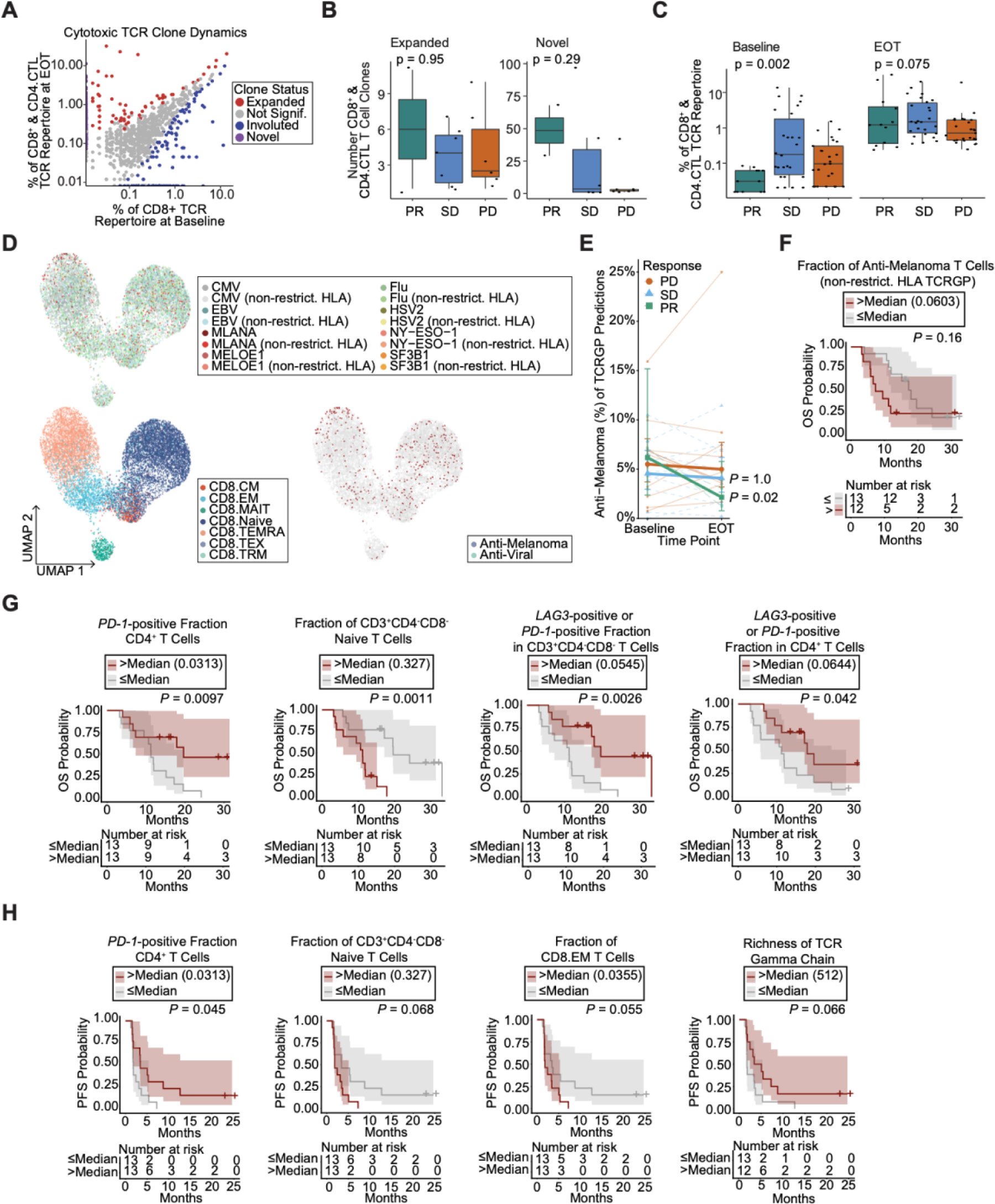
TCR epitope specificity analysis for patient-derived T cells identifies anti-melanoma T cells. (A) Volcano plot depicting the comparison of significantly altered clonal status in EOT versus baseline levels, with statistically significant clones determined via a two-sided Fisher’s exact test (P<0.05). (B) Boxplot summarizing the number of significantly expanded or novel CD8^+^ TCR clones associated with therapy response. (C) Boxplots comparing the percentages of TCR clones composing the cytotoxic TCR repertoire at baseline and EOT. Box plots depict the median (center line), interquartile range (box), and whiskers extending to 1.5 x the interquartile range. (D) UMAP plot of CD8^+^ T cells with high-confidence, HLA-restricted TCR epitope prediction results, with corresponding plots for T cell subtype and epitope specification category. TCR epitope predictions from the TCRGP algorithm include high-confidence HLA-restricted calls when possible, or lower-confidence, non-HLA-restricted modeling predictions. (E) Line plot depicting the percentage of anti-melanoma T cells relative to patient total T cells with non-HLA-restricted TCRGP predictions. Patients from PR, SD, and PD cohort are indicated by green, blue, and red lines, respectively. Response cohort-summarized lines are shown with thick lines and error bars. *P* value indicates significance testing from a fitted generalized linear mixed-effects model including both time points (baseline and EOT) and for the SD and PR cohorts relative to the PD cohort. (F) KM curve for OS using median-dichotomized stratification of anti-melanoma fraction relative to patient total T cells with non-HLA-restricted TCRGP predictions. The red line indicates the patients with baseline anti-melanoma fraction greater than the median threshold (as indicated in the legend). 95% confidence interval for the curves of both groups is indicated by the surrounding boundaries. The corresponding risk table is included below the survival curve. Nominal *P* values were generated by log-rank testing. (G) KM curve for OS using median-dichotomized stratification of baseline immune features including abundance of T cell subtypes and *LAG-3*/*PD-1*-positive T cells. (H) KM curve for PFS using median-dichotomized stratification of baseline immune features.

To further characterize cytotoxic T cell dynamics, we used the T cell receptor Gaussian process (TCRGP) classifier, a machine-learning framework for predicting TCR antigen specificity [19]. Non-HLA-restricted TCRGP predictions were successfully obtained for CD8^+^ T cells from 96.2% of patients at baseline (25/26), 100% at mid-treatment (5/5), and 100% at end of treatment (EOT; 22/22), yielding putative antigen-specificity assignments for 12,952 CD8^+^ T cells. Using high-confidence HLA-restricted TCRGP predictions, we obtained putative antigen-specificity assignments for 3,817 CD8^+^ T cells from 84.6% of patients at baseline (n = 22/26), 80% of patients at mid-treatment (n = 4/5), and 81.8% of patients at EOT (n = 18/22) (**figure 5D**). For the 25 patients with successful non-HLA-restricted predictions, putative anti-melanoma T cells (as defined by predicted TCR specificity for MLANA (MART1), MELOE1, NY-ESO, or SF3B1) were detectable in all baseline (25/25), mid-treatment (5/5), and EOT (22/22) time points. In contrast, among patients with successful HLA-restricted predictions, putative anti-melanoma T cells were detected in 40.9% of patients at baseline (9/22), 25.0% at mid-treatment (1/4), and 44.4% at EOT (8/18).

To determine whether the proportion of putative anti-melanoma T cells varied longitudinally by treatment response, we fitted generalized linear mixed-effects models to compare anti-melanoma T cell fractions across time points and response groups, using both non-HLA-restricted and HLA-restricted TCRGP predictions (and excluding anti-SF3B1 predictions due to being a mutant-specific epitope). In the non-HLA-restricted analysis, the longitudinal pattern of anti-melanoma T cell fractions differed significantly between the PR and PD cohorts (*P* = 0.02), whereas the corresponding difference between the SD and PD cohorts was not significant (*P* = 1.0). The overall anti-melanoma T cell fractions, averaged across time points, did not differ significantly between the SD and PD cohorts (*P* = 0.5) or between the PR and PD cohorts (*P* = 0.8) (**figure 5E**). The HLA-restricted analysis yielded a similar result, with a significant longitudinal difference between the PR and PD cohorts (*P* = 0.007), but no other significant association.

To further characterize putative tumor-reactive T cells, we performed differential expression (DE) analyses comparing high-confidence anti-melanoma and anti-viral T cells identified using HLA-restricted TCRGP predictions. Analyses were stratified by treatment response (PR, SD, or PD) and performed separately at baseline, at EOT, and across pooled time points (**supplemental table S8**). *LAG3* expression did not differ significantly between anti-melanoma and anti-viral T cells in any response cohort or at any time point (all adjusted *P* > 0.05). *PD-1* was significantly upregulated in anti-melanoma versus anti-viral T cells in the PR cohort at baseline (log2FC = 6.8, adjusted *P* = 0.000002), but not in the SD or PD cohorts at baseline or in any cohort at other time points. *TIGIT* was also significantly upregulated in anti-melanoma versus anti-viral T cells in the PR cohort at baseline (log2FC = 3.8, adjusted *P* = 0.000007) and across pooled time points (log2FC = 3.5, adjusted *P* = 0.000003), but not in the SD or PD cohorts. No significant differences were observed in *HAVCR2*, *CD160*, *CD244*, or *VSIR* expression between anti-melanoma and anti-viral T cells in any response cohort or at any time point.

We next compared gene expression in putative anti-melanoma T cells across response cohorts using pooled time points (**supplemental table S8**). *CMC1* expression was significantly higher in the anti-melanoma T cells from the PR cohort than in the SD cohort (log2FC = 3.4, adjusted *P* = 0.00000004) and the PD cohort (log2FC = 2.6, adjusted *P* = 0.004). Additionally, *GZMK* expression was significantly higher in the PR cohort than in the SD cohort, whereas *CD74*, *B2M*, *NKG7*, *GZMM*, *GZMA*, and *CCL5* were significantly higher in the PR cohort than in the PD cohort. No DEGs overlapped between the PR-versus-PD and SD-versus-PD comparisons. In the SD-versus-PD comparison, anti-melanoma T cells in the SD cohort exhibited lower expression of genes associated with AP-1 signaling and early T cell activation, including *FOS*, *JUN*, *JUNB*, *CXCR4*, and *CD69*, alongside higher expression of genes associated with effector differentiation, including *FGFBP2*, *EFHD2*, and *KLRB1*. Furthermore, *DUSP1* expression was significantly lower in the anti-melanoma T cells from the SD cohort than in both the PR and PD cohorts.

### LAG-3/PD-1 blockade is not strongly associated with altered clonality of gamma-delta T cells, but increased clonality of gamma-delta chains is associated with SD

Next, we investigated gamma-delta T cell dynamics by bulk VDJ sequencing and analysis of the TCR gamma (TRG) and delta (TRD) chains (**supplemental table S6-S7**). We observed a significant increase in TRG clonality in the SD cohort compared with the PD cohort (*P* = 0.02), which persisted at EOT (*P* = 0.05) (**supplemental figure S5C**). TRD chain clonality was also highest in the SD cohort and significantly increased for the SD versus PD cohort at baseline (*P* = 0.003) and at EOT (*P* = 0.006) (**supplemental figure S5D**). However, clonality of the TRG and TRD chains was not significantly different between PR and PD cohorts at baseline (*P* = 0.8, *P* = 0.5, TRG and TRD, respectively) or at EOT (*P* = 0.9, both) or between PR and SD cohorts at either baseline (*P* = 0.2, *P* = 0.1, TRG and TRD, respectively) or EOT (*P* = 0.5, *P* = 0.1, TRG and TRD, respectively). Unlike TRA and TRB chains, we found no significant change in clonality for TRG or TRD chains at EOT compared to baseline, nor clonal expansion for time points collected during therapy compared to baseline or to EOT time points.

### LAG-3/PD-1 blockade is associated with altered B cell response in SD and PD cohorts

We sought to investigate humoral response to LAG-3/PD-1 blockade in metastatic UM with bulk VDJ sequencing of the B cell Receptor (BCR) immunoglobulin heavy chain (IgH), Kappa light chain (IgK), and Lambda Light Chain (IgL) (**supplemental table S9**). Clonality for IgH, IgK, and IgL chains was not significantly different between cohorts at baseline or at EOT (**supplemental table S10**). We did observe significantly increased Shannon diversity scores for the IgH (*P* = 0.04), IgL (*P* = 0.01), and IgK (*P* = 0.001) in the SD cohort compared to the PD cohort at EOT. Rather, we found that IgH richness significantly increased in the PD cohort EOT compared with paired baseline samples (*P* = 0.02). In the subset of the SD cohort with mid-treatment sampling (n = 4), we found IgH richness significantly increased in mid-treatment samples compared to baseline (*P* = 0.04), and in EOT samples compared to both baseline (*P* = 0.04) and mid-treatment (*P* = 0.04) time points.

To evaluate the coupling of T cell and B cell response, we conducted a comparative analysis of bulk BCR chain dynamics compared to bulk TCR-seq and scTCR-seq data. IgH clonality compared to TRA and TRB (**supplemental figure S6A-G**) demonstrated a weak negative association (Rho = -0.2, *P* = 0.04) (**supplemental figure S6D**) as determined by scTCR-seq; however, this was not seen with the bulk TRA/TRB clonality (Rho = -0.02, *P* = 0.8) (**supplemental figure S6A**). IgK clonality showed similar trends without significance (**supplemental figure S6B-E**). IgL clonality demonstrated a negative correlation compared to TRA/TRB clonality for both bulk TCR-seq (Rho = -0.2, *P* = 0.05) (**supplemental figure S6C**) and scTCR-seq (Rho = -0.2, *P* = 0.07) (**supplemental figure S6F**). Bulk BCR-seq chain clonality did not show significant correlation with TRG and TRD chains (**supplemental figure S6G-I**).

### Correlative biomarkers associated with adverse events

To identify circulating biomarkers linked to treatment-related adverse events (AEs), we performed a pseudobulk analysis comparing CD3+CD4-CD8-, CD4+, and CD8+ T cells (both at baseline and end-of-treatment time points) in patients who experienced an adverse event to those who did not. One patient in the PR cohort experienced treatment-related pleural effusion (supplemental table S3) (**supplemental table S11-S12**). Furthermore, two patients experienced a grade 3 increase in lipase levels. Comparison of AE-associated DEGs by T cell type revealed the greatest number of DEGs involved circulating CD4+ T cells (**supplemental figure S7A**), many exhibiting peak expression during treatment (**supplemental figure S7B**) (**supplemental table S13**). The patient cohort experiencing related adverse events did not exhibit a significant difference in any subtype of circulating T cells; however, the analysis indicated a near-significant trend of reduced abundance of mucosal-associated invariant T cells (CD8.MAIT) (P = 0.06) and central memory CD8+ T cells (CD8.CM) (P = 0.09), alongside a relative increase in GNLY+ cytotoxic-like CD4+ T cells (CD4.CTL_GNLY) (P = 0.09) (**supplemental figure S7C**). Recent studies indicate that CD8.MAIT cells suppress alloreactive T cells, exhibiting more significant inhibitory effects on CD4+ T cells than on CD8+ T cells [20]. Therefore, a decrease in CD8.MAIT cells could indicate an increased risk for AEs mediated by overreactive CD4+ T cells. However, this hypothesis requires further investigation to verify these associations and establish the mechanism involved.

### Baseline immune features associated with survival

Consistent with the generalized linear mixed-effects analyses of anti-melanoma T cell fractions by treatment response, baseline anti-melanoma T cell fractions were not significantly associated with overall survival (OS) in median-dichotomized Kaplan–Meier (KM) analyses (**figure 5F**). To further investigate baseline immune features associated with clinical outcomes, we characterized T cells expressing *LAG3* (*LAG3*-positive), *PDCD1* (*PD-1*-positive), or both markers (dual-positive). We then performed KM analyses of progression-free survival (PFS) and OS after median-based dichotomization of baseline immune-subset fractions and the fractions of *LAG3*-positive, *PD-1*-positive, positive for either, or dual-positive T cells. (**figure 5G,H**).

Several baseline immune features were nominally associated with OS. Increased fractions of naive CD3^+^CD4^−^CD8^−^ T cells were associated with a significant difference in OS (*P* = 0.001). Within the CD3^+^CD4^−^CD8^−^ compartment, OS was also associated with the fractions of *LAG3*-positive or *PD-1*-positive T cells (*P* = 0.003), *PD-1*-positive T cells (*P* = 0.003), *LAG3*-positive T cells (*P* = 0.006), and dual *LAG3*-positive/*PD-1*-positive T cells (*P* = 0.01) (**figure 5G**). OS was also associated with the fraction of *PD-1*-positive CD4^+^ T cells (*P* = 0.01), the LAG3-positive fraction among all T cells (*P* = 0.04; not shown), and the fraction of CD4^+^ T cells expressing *LAG3* or *PD-1* (*P* = 0.04) (**figure 5G**). Despite the increased CD8.TEX fraction observed in the PR cohort, the baseline fraction was not significantly associated with OS (*P* = 0.8). No significant OS associations were observed for the fractions of CD8.EM cells (*P* = 0.4), CD8.MAIT cells (*P* = 0.4), regulatory T cells (CD4.Treg; *P* = 0.9), CD3^+^CD4^−^CD8^−^ γδ T cells (*P* = 0.4), or naive CD4^+^ T cells (*P* = 0.3) (not shown). Similarly, baseline bulk VDJ sequencing-based clonality and richness for TCR alpha, beta, gamma, and delta chains and for BCR IgL, IgK, or IgH were not significantly associated with overall survival (all *P*>0.1).

In KM analyses of PFS, a higher baseline fraction of *PD-1*-positive CD4^+^ T cells was associated with a difference in PFS (*P* = 0.05). Associations including richness of TCR gamma chain (*P* = 0.07), naive CD3^+^CD4^-^CD8^-^ T cell fractions (*P* = 0.07) and effector-memory CD8^+^ T cell fractions (*P* = 0.06) did not reach statistical significance (**figure 5H**). No other baseline immune features were significantly associated with PFS in these analyses.

We next used univariable Cox proportional hazards models to assess associations between baseline immune features, including TCRGP-derived anti-melanoma T cell fractions, and PFS or OS (**supplemental table S14)**. For PFS, increased richness of the TCR gamma chain at baseline was the only baseline metric significantly associated with reduced hazard of progression before FDR correction (HR = 0.57, 95% CI = 0.37–0.87, *P* = 0.009). No baseline immune phenotype was significantly associated with PFS after FDR correction (all FDR-adjusted *P* ≥ 0.399). For OS, a higher fraction of naive CD3^+^CD4^−^CD8^−^ T cells was associated with an increased hazard of death (HR = 3.05, 95% CI = 1.23–7.52, *P* = 0.02). Conversely, higher fractions of CD3^+^CD4^−^CD8^−^ T cells expressing *LAG3* or *PD-1* (HR = 0.43, 95% CI = 0.21–0.89, *P* = 0.02), *PD-1* (HR = 0.50, 95% CI = 0.26–0.98, *P* = 0.05), or *LAG3* (HR = 0.49, 95% CI = 0.24–0.98, *P* = 0.05) were associated with a lower hazard of death. However, none of these associations remained statistically significant after FDR correction (all FDR-adjusted P ≥ 0.386).

## DISCUSSION

This phase II study evaluated relatlimab plus nivolumab in metastatic uveal melanoma and integrated longitudinal single-cell and immune-repertoire profiling to characterize circulating T-cell dynamics. Response rates were modest and similar to those reported with other checkpoint inhibitor regimens [2, 3, 21]. The primary ORR was 7.7% (2/26) and the full-set ORR was 7.4% (2/27), with a median PFS of 2.4 months and median OS of 12.0 months; both observed partial responses were brief, underscoring the persistent challenge of overcoming resistance to immune checkpoint blockade in metastatic UM. The regimen did not meet the prespecified ORR threshold for demonstrating promise under the trial design. Nevertheless, the longitudinal immune analyses identified candidate features associated with response and resistance that warrant further investigation.

A central finding was the detection of putative melanoma-reactive T cells before treatment in most evaluable patients using non-HLA-restricted TCR Gaussian process (TCRGP) predictions. Although these assignments require experimental validation, their widespread detection suggests that the circulating T cell repertoire may contain clonotypes with predicted specificity for melanoma-associated antigens even in patients who subsequently experience progressive disease. Thus, the presence of putative tumor-reactive T cells alone may be insufficient for effective tumor control. Their abundance, functional state, capacity for expansion, trafficking to tumor sites, and susceptibility to immunosuppressive mechanisms may be more consequential. This interpretation is consistent with evidence that the efficacy of checkpoint blockade depends on the state and dynamics of antitumor T cell populations, rather than simply on their presence [22]. Importantly, the overall fraction of TCRGP-predicted anti-melanoma T cells did not significantly distinguish response groups, emphasizing that antigen-specificity predictions alone may not provide a sufficient biomarker of therapy outcomes.

Several complementary analyses implicated CD8^+^ T cell remodeling in clinical response. Patients achieving partial response (PR) exhibited a higher baseline proportion of circulating CD8^+^ T cells and enrichment of exhausted CD8^+^ T cell states (CD8.TEX), followed by a relative reduction in CD8.TEX and an increase in terminally differentiated effector-memory CD8^+^ T cells (CD8.TEMRA) at end of treatment (EOT). In parallel, patient-paired differential expression analyses demonstrated more extensive treatment-associated transcriptional changes in the PR and stable disease (SD) cohorts than in the progressive disease (PD) cohort. The particularly large number of differentially expressed genes in CD8^+^ T cells from patients with PR further implicates this compartment in treatment-associated immune remodeling. These observations are broadly consistent with previous single-cell analyses of LAG-3/PD-1 blockade in cutaneous melanoma, which demonstrated substantial changes in immune states and TCR repertoires during treatment [14]. However, the specific cellular and transcriptional patterns observed in UM may reflect disease-specific features and warrant independent validation.

The transcriptional findings also suggest that treatment outcome is associated with differences in the regulation of T cell activation and differentiation. Treatment-associated changes involved AP-1-related transcription factors, including *FOS*, *JUN*, *JUNB*, and *JUND*, as well as *DUSP1* and genes implicated in cellular trafficking and homeostasis, including *CXCR4*. The divergent expression patterns of *JUN* and *DUSP1* across response groups indicate that these pathways may be regulated differently during treatment in patients with clinical activity compared to those with progressive disease. Because AP-1 activity and *DUSP1* expression can vary with the timing, intensity, and feedback regulation of T cell activation, these changes cannot be interpreted as direct measures of antitumor function in isolation. At baseline, CD8^+^ T cells from patients with PR also exhibited higher expression of several immune-associated genes, including *IFNG*, *STAT1*, *CD69*, *GZMK*, *ISG15*, and *CXCR4*, compared with patients with PD. These differences suggest that a pre-existing immune-effector and activation-associated transcriptional state may be associated with subsequent response. Nevertheless, the small number of patients achieving PR precludes reliable identification of a predictive gene signature, and these candidate features require validation in larger cohorts.

TCR repertoire analyses provided an additional context to T cell response to LAG-3/PD-1 blockade. Patients with PR exhibited clonal expansion and greater changes in repertoire diversity, with corresponding differences in clonality supported by both single-cell and bulk TCR sequencing. In one PR patient, clonotypes that became hyperexpanded at EOT arose from clones that were not initially dominant, while some baseline hyperexpanded clones contracted. We also observed a greater number of newly detected clonotypes after treatment in the PR cohort. Together, these findings suggest that response may involve the restructuring of the circulating T cell repertoire rather than uniform expansion of pre-existing dominant clones. Moreover, clonal expansion was also observed in some patients with SD and PD, indicating that repertoire expansion alone is not sufficient for tumor control. In the small subset of patients with mid-treatment samples, TCR clonality increased during treatment and subsequently contracted in patients with SD who progressed. These longitudinal observations support the importance of treatment kinetics but require confirmation in larger cohorts.

The transcriptional states of putative anti-melanoma T cells differed by response group. Among high-confidence HLA-restricted TCRGP assignments, *PD-1* and *TIGIT* expression were higher in predicted anti-melanoma than anti-viral T cells at baseline in the PR cohort, whereas these differences were not observed in the SD or PD cohorts. This finding raises the possibility that some tumor-reactive T cells in responding patients were already engaged in antigen-associated responses before therapy and expressed inhibitory receptors that could limit their activity. Across pooled time points, predicted anti-melanoma T cells from the PR cohort also showed higher expression of genes associated with cytotoxic function compared with the PD cohort. These results support a model in which the functional state of putative tumor-reactive T cells, rather than their predicted specificity alone, may be relevant to treatment outcome. However, TCRGP-based assignments remain computational predictions, and direct antigen-recognition assays and tumor-based analyses will be necessary to establish the specificity and functional significance of these populations.

An additional finding was the higher expression of *LAG3*, *PDCD1*, and *HAVCR2* in circulating CD8^+^ T cells from patients with PR at EOT, despite the relative reduction in the CD8.TEX population. This apparent discrepancy highlights the distinction between inhibitory-receptor expression and a broader exhausted cellular state. Inhibitory receptors may be expressed during ongoing antigen stimulation and adaptive immune regulation, and their expression does not independently establish terminal dysfunction. The observed increases could reflect treatment-associated activation, adaptive checkpoint regulation, or changes in the composition of circulating CD8^+^ T cell populations. Further investigation will be required to elucidate the underlying mechanism. Nonetheless, the concurrent changes in cellular composition, gene expression, and TCR clonality suggest that inhibitory-receptor expression should be interpreted in the context of broader immune-cell states and longitudinal dynamics.

Although most analyses focused on αβ T cells, the γδ TCR and B cell receptor (BCR) findings suggest that additional immune compartments may also change during treatment. Higher γδ TCR clonality in the SD cohort compared with the PD cohort was observed at baseline and EOT, raising the possibility that γδ T cell populations are associated with disease control through mechanisms distinct from conventional αβ T cell responses. Similarly, BCR diversity was higher in the SD than PD cohort at EOT, while immunoglobulin heavy-chain richness increased over time in subsets of patients with SD and PD. These findings suggest treatment-associated changes in the circulating B cell repertoire but do not establish whether they reflect antitumor humoral immunity or nonspecific immune activation. The modest associations between BCR and αβ TCR clonality further suggest that these compartments may exhibit partially distinct repertoire dynamics.

Several baseline immune features were associated with OS in exploratory analyses, including the abundance of selected *LAG3*- or *PD-1*-expressing T cell populations. These associations may reflect underlying immune state or disease biology. Furthermore, we found that increased richness of the TCR gamma chain was associated with increased PFS. As this was a single-arm design, treatment-specific predictive value cannot be determined.

We also explored immune features associated with treatment-related AEs. Patients experiencing AEs exhibited transcriptional changes that were most prominent in circulating CD4^+^ T cells, together with trends toward increased abundance of GNLY-expressing cytotoxic-like CD4^+^ T cells and reduced abundance of MAIT-like CD8^+^ T cells, a population previously implicated in AEs [23]. These observations raise the possibility that distinct immune programs contribute to treatment-associated toxicity and antitumor activity. However, the cellular abundance differences did not reach nominal statistical significance, and the small number of patients with severe AEs limits interpretation. Furthermore, associations observed in samples collected during or after treatment may reflect consequences of toxicity or treatment exposure rather than pre-existing susceptibility. These findings should therefore be regarded as exploratory rather than as direct evidence for predicting or preventing immune-related toxicity.

Several limitations should be considered. First, the cohort of evaluable patients was small, particularly the PR group. Estimates of response-associated differences are consequently imprecise and vulnerable to individual-patient effects. Next, the single-arm design precludes separation of treatment-specific immune effects from changes associated with disease evolution or other factors. Additionally, analyses investigating relative abundance do not show absolute abundance measurements. Furthermore, an increased number of significant DEGs does not necessarily mean stronger biological remodeling and can only provide hypotheses requiring further experimental validation. Finally, it is important to note that peripheral blood profiling may not adequately sample immune states or clonal dynamics within the tumor microenvironment. Larger prospective studies incorporating serial blood sampling, tumor biopsies, functional antigen-specificity assays, and independent biomarker validation are needed to determine whether these features can inform patient selection or treatment monitoring.

In conclusion, this study provides a longitudinal, multi-omic characterization of circulating immune responses to LAG-3/PD-1 blockade in metastatic UM. The findings suggest that partial response was associated with coordinated remodeling of circulating CD8^+^ T cell states, transcriptional programs, and TCR repertoires. Exploratory associations involving inhibitory-receptor expression, γδ T cell clonality, B cell repertoire diversity, and adverse events identify additional hypotheses for investigation. Larger prospective studies incorporating tumor-based analyses, functional antigen-specificity assays, and independent biomarker validation are needed to determine whether these features can inform treatment selection or monitoring.

## DECLARATIONS

### Ethics Approval and Consent to Participate

The study was approved by the Institutional Review Board of the University of Miami. Written informed consent was obtained from all patients prior to participation and collection of human tissue samples. The corresponding ClinicalTrials.gov identifier is NCT04552223.

### Consent For Publication

Not applicable. No individually identifiable patient information or identifiable images are included in this manuscript.

### Availability of Data and Material

In addition to the data available within the Supplementary Information, data is publicly available at the Dryad Research Data Repository: https://doi.org/10.5061/dryad.0rxwdbshd. This public repository contains the processed gene expression matrices for scRNA-seq, scTCR-seq data, bulk VDJ sequencing results, and descriptive metadata. This study utilizes established software as cited in the Methods sections.

### Authors’ Contributions

J.L., J.W.H., and Z.M.C. conceived and designed the study. J.J.D., C.L.D., and M.A.D. provided technical assistance for study design. J.J.D., M.A.D., I.M.R., and J.H. performed bioinformatic and statistical analyses, interpreted the data, and generated the figures. J.J.D. curated and integrated multi-omic datasets and developed computational workflows for downstream analyses. C.L.D., I.M.R., L.H.A., L.F., J.K., C.E., E.B.L., S.S., N.C., and A.C. contributed to data acquisition and preprocessing. J.L., J.W.H., and Z.M.C. supervised the study and provided advice and expertise throughout the project. J.J.D., J.L., and J.W.H. drafted the manuscript. All authors contributed to manuscript revision, reviewed the final version of the manuscript, and approved submission.

## Acknowledgments

We thank all the patients who participated in this study and helped advance our care of patients with uveal melanoma.

## Authors’ Information

Corresponding authors: J. William Harbour and Jose Lutzky, MD

## LIST OF ABBREVIATIONS

AE: adverse event
AIRR-seq: adaptive immune receptor repertoire sequencing
BCR: B cell receptor
CBR: clinical benefit rate
CI: confidence interval
CONSORT: CONsolidated Standards Of Reporting Trials
CR: complete response
DCR: disease control rate
DEG: differentially expressed gene
DoR: duration of response
ECOG: Eastern Cooperative Oncology Group
EOT: end of treatment
FDR: false discovery rate
GSEA: gene set enrichment analysis
HR: hazard ratio
ICI: immune checkpoint inhibitor
KM: Kaplan-Meier
LAG3: lymphocyte-activation gene 3
LDH: lactate dehydrogenase
MSigDB: Molecular Signatures Database
NF-κB: nuclear factor kappa B
ORR: objective response rate
OS: overall survival
PBMC: peripheral blood mononuclear cell
PD: progressive disease
PD-1: programmed cell death protein 1
PFS: progression-free survival
PR: partial response
RECIST: Response Evaluation Criteria in Solid Tumors
SAE: serious adverse event
scRNA-seq: single-cell RNA sequencing
scTCR-seq: single-cell T cell receptor sequencing
SD: stable disease
TCR: T cell receptor
TCRGP: T cell receptor gene Gaussian Process
TRA: T cell receptor alpha chain
TRB: T cell receptor beta chain
TRD: T cell receptor delta chain
TRG: T cell receptor gamma chain
UMI: unique molecular identifier
UM: uveal melanoma
UMAP: Uniform Manifold Approximation and Projection
ULN: upper limit of normal
VDJ: variable, diversity, and joining.

