## Supplemental Materials for "Phase II clinical trial of relatlimab and nivolumab in metastatic uveal melanoma: Patient outcomes and T cell dynamics at single-cell resolution"

### SUPPLEMENTAL FIGURES

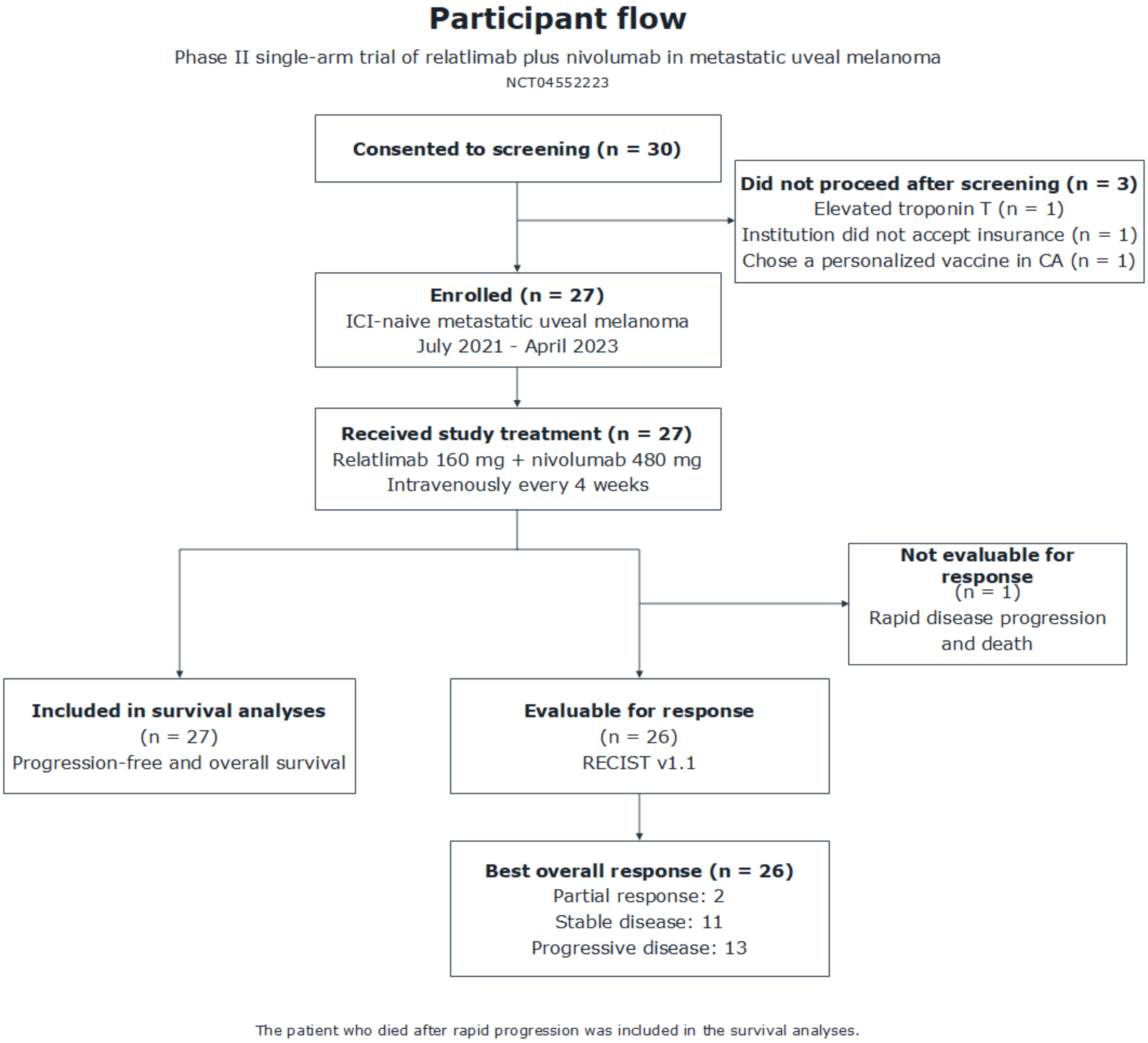

**Supplemental Figure S1.** CONsolidated Standards Of Reporting Trials (CONSORT) diagram.

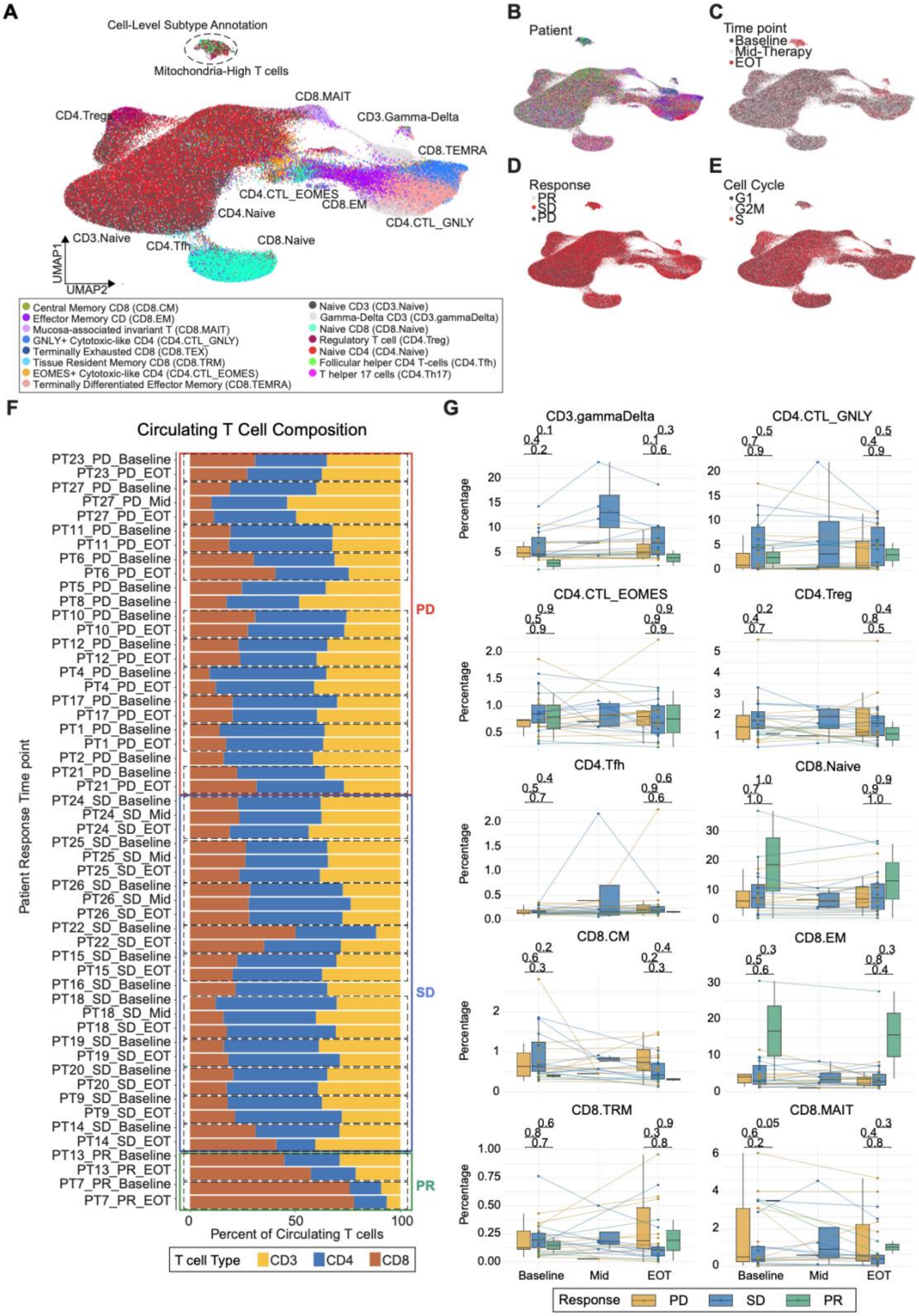

**Supplemental Figure S2.** (A-E) Uniform Manifold Approximation and Projection (UMAP) dimension reduction plot of circulating T cells with color indicating (A) T cell subtype annotation, (B) patient source, (C) collection timepoint, (D) therapy response, and (E) and cell cycle phase. The UMAP plot of T cell subtype annotation includes a dashed oval around a cluster of mitochondrial high T cells of multiple T cell subtypes. (F) Stacked bar plot depicting the relative abundance of $CD3^+CD4^-CD8^-$, $CD4^+$, and $CD8^+$ T cells per sample, with patient-matched samples grouped by dashed rectangles. The solid rectangles indicate therapy response. (G) Boxplot displaying the percentage of $CD3^+CD4^-CD8^-$, $CD4^+$, and $CD8^+$ T cells relative to all T cells for enrolled patients at baseline (n = 26), mid-treatment (n = 5), and EOT (n = 22). *P* values were determined by two-tailed Wilcoxon test.

**A**

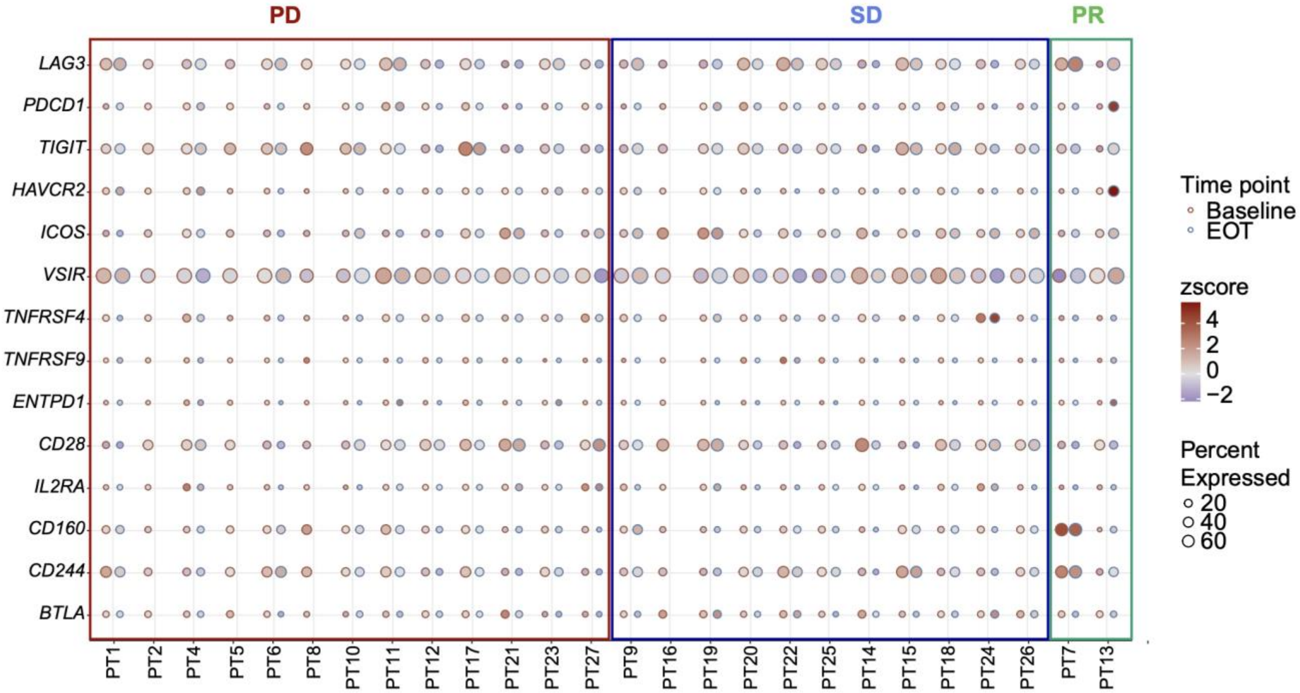

**Supplemental Figure S3.** (A) Dot plot showing the expression of immune checkpoint molecules for circulating $CD8^+$ T cells by individual case, with the left dot indicating baseline values and the right dot representing EOT values. Displayed cases include 26 cases at baseline and 22 patients at EOT. Cases are grouped according to therapy response.

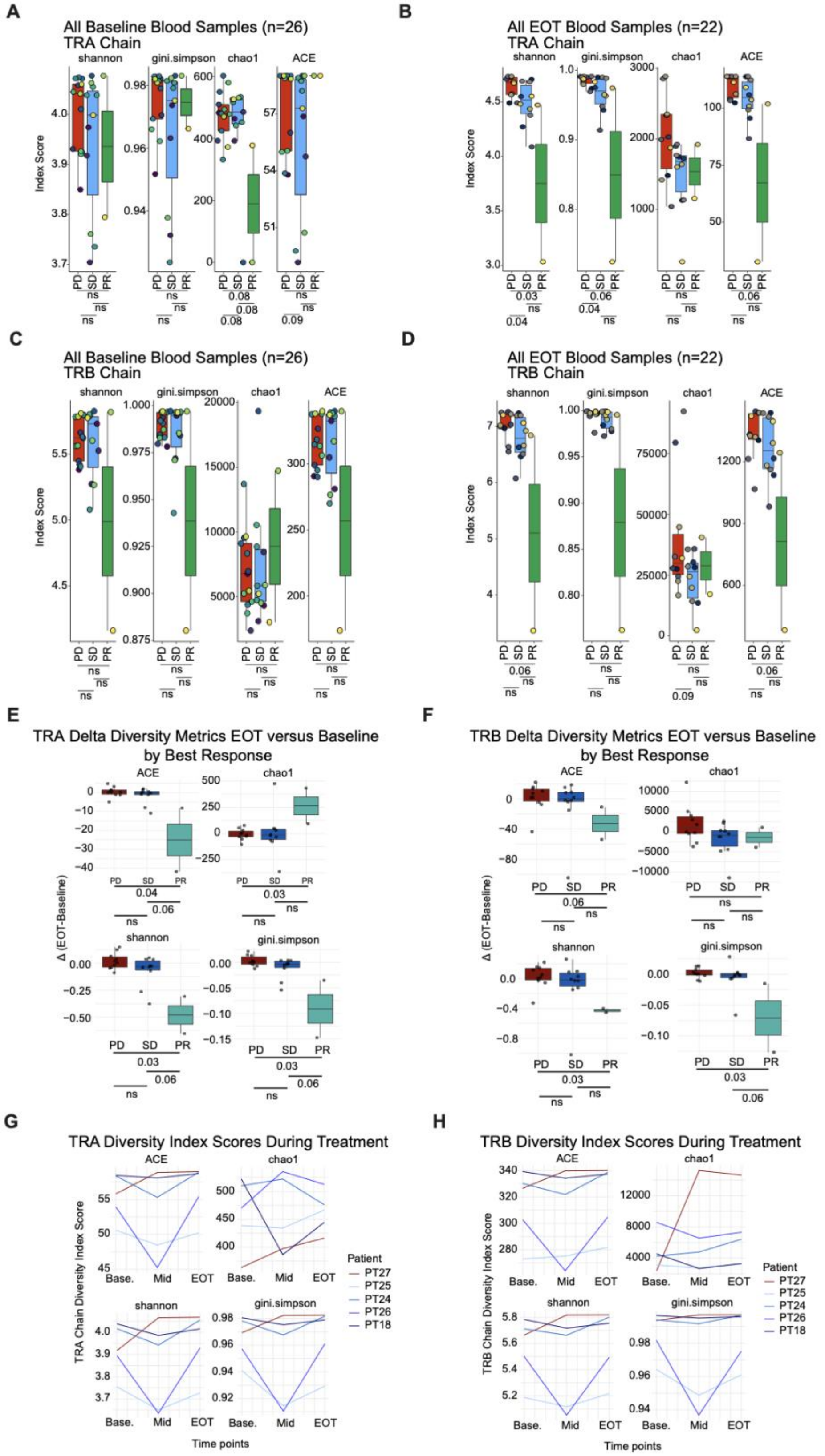

**Supplemental Figure S4.** (A-D) Box plot demonstrating various TCR diversity index scores by patient for TRA chain of circulating T cells (A) at baseline (n = 26) and (B) at EOT (n = 22), along with the TRB chain of circulating T cells (C) at baseline (n = 26) and (D) at EOT (n = 22). (E) Box plot demonstrating patient-matched change in TRB chain diversity index scores at EOT compared to baseline scores. Significance was determined by two-tailed Wilcoxon tests, with *P* values > 0.1 not shown. Line plots for 5 patients with mid-treatment samples showing a drop in TRB chain diversity measures from baseline to mid-treatment timepoints. SD patients (n = 4) are depicted by blue lines while the PD patient (n = 1) is indicated by the red line. Box plots denote the median (center line), interquartile range (box), and whiskers extending to 1.5 times the interquartile range.

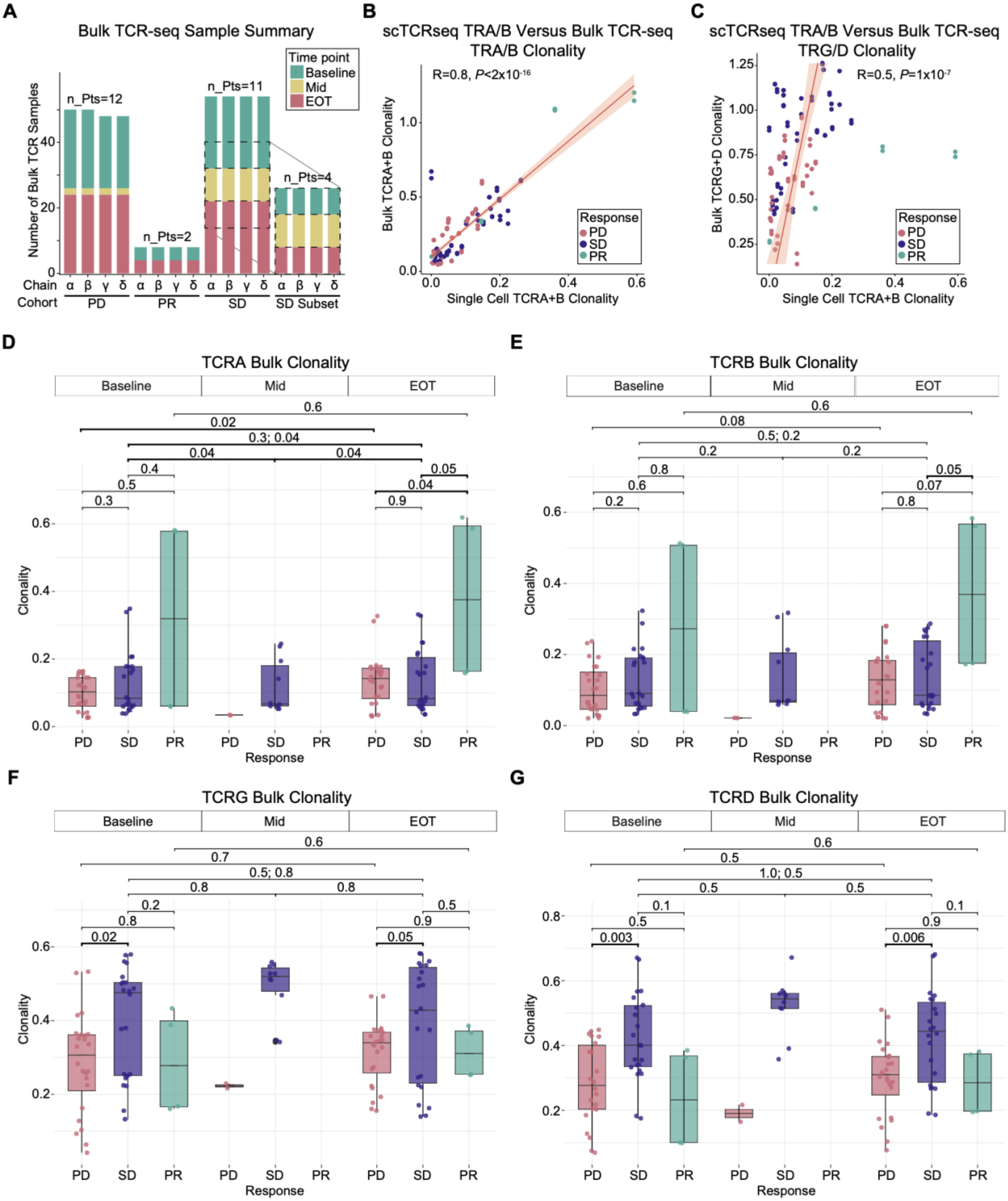

**Supplemental Figure S5.** (A) Stacked bar plot summarizing the distribution of bulk TCR-seq samples collected for the TCR alpha (TRA, indicated by α in x-axis), beta (TRA, β), gamma (TRG, γ), and delta (TRD, δ) across LAG-3/PD-1 blockade. (B-C) Scatterplot showing the summated clonality of TRA (n = 138 samples,

29 patients) plus TRB (n = 138 samples, 29 patients) chains determined by bulk TCR-seq analysis (y-axis) compared to the summated clonality of TRA plus TRB chains determined by scTCR-seq (x-axis). The solid red line indicates the linear regression, and the surrounding transparent red boundaries denote the 95% confidence interval. Spearman's rank correlation, calculated from rank differences, was used to assess the monotonic relationship between variables and tested against the null hypothesis of no association via a t-approximation. (D-G) Cohort-grouped bar plot depicting clonality across baseline, mid-treatment, and EOT timepoints for (D) TRA, (E) TRB, (F) TRG (n = 136 samples, 29 patients), and (G) TRD (n = 136 samples, 29 patients) chains. Box plots denote the median (center line), interquartile range (box), and whiskers extending to 1.5 times the interquartile range. Significance between cohorts at specific timepoints determined by unpaired two-tailed Wilcoxon tests, while the significance of intra-cohort comparisons across timepoints was determined by paired Wilcoxon tests. *P* values for the SD intra-cohort comparisons of EOT versus baseline timepoints are shown for the complete SD cohort (n = 11 patients), followed by the *P* value for the subset of SD cohort with mid-treatment timepoints collected (n = 4). Methods section provides further details on the analysis used to generate scTCR-seq and bulk TCR-seq analysis. Source data includes the exact statistical analysis used, *P* values, and raw values for all plots.

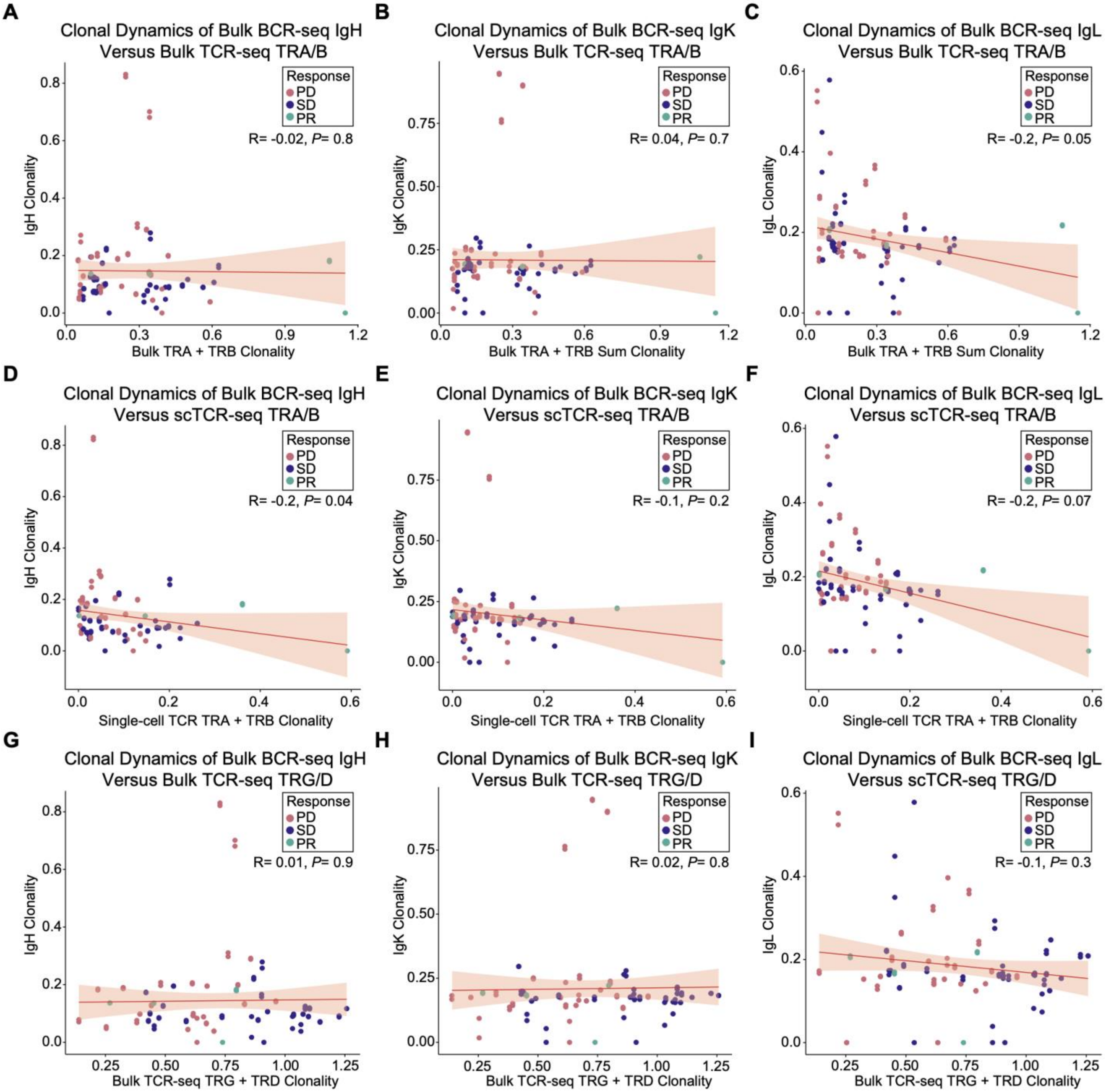

**Supplemental Figure S6.** (A-I) Scatterplots depicting the B cell clonality of immunoglobulin chains compared to T cell clonality. a-c, Scatterplots comparing bulk BCR-seq clonality for (A) IgH, (B) IgK, and (C) IgL (y-axis) versus the summed clonality of TRA (n = 138 samples, 29 patients) plus TRB (n = 138 samples, 29 patients) chains determined by bulk TCR-seq analysis (x-axis). (D-F) Scatterplots comparing clonality for (D) IgH, (E) IgK, and (F) IgL versus the summed clonality of TRA plus TRB chains as determined by scTCR-seq (x-axis). (G-I) Scatterplots showing clonality for (G) IgH, (H) IgK, and (I) IgL compared to the summed clonality of TRG plus TRD chains determined by scTCR-seq (x-axis). Dot color indicates response cohorts, with red, blue, and green indicating progressive disease (PD), stable disease (SD), and partial responders (PR), respectively. Linear regression and 95% confidence interval are indicated by the red line and light red boundaries, respectively. Spearman's rank correlation, calculated from rank differences, was used to assess the monotonic relationship between variables and tested against the null hypothesis of no association via a t-approximation to determine the *P* value.

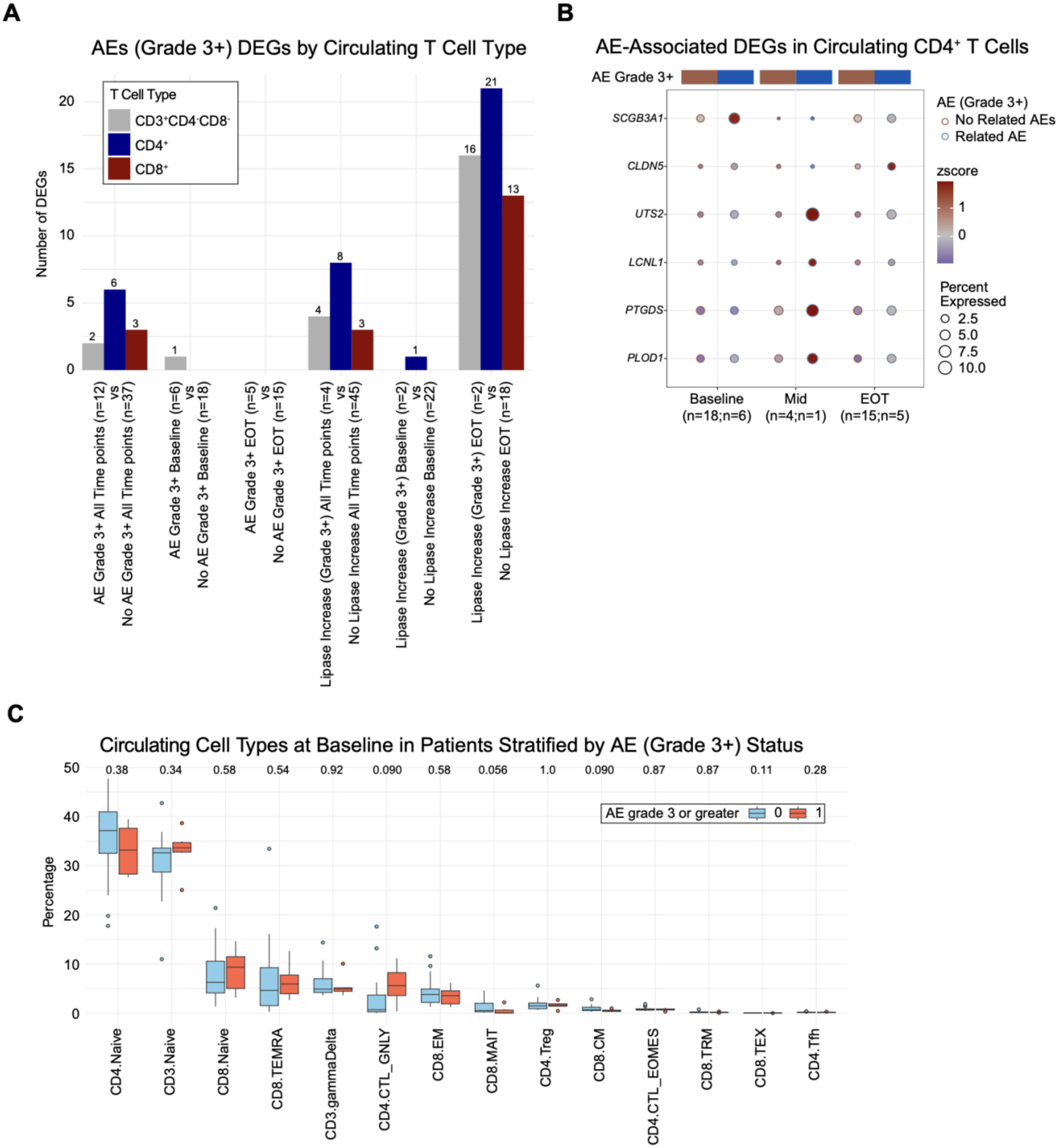

**Supplemental Figure S7.** (A) Grouped bar plot depicting the number of differentially expressed genes (DEGs) in pseudobulk analysis of circulating T cells according to the development of relative adverse events (AEs) of grade 3 or greater, with bars indicating DEGs from $CD3^+CD4^-CD8^-$, $CD4^+$, and $CD8^+$ T cells. (B) Dot plot comparing expression of DEGs in circulating $CD4^+$ T cells by time point and AE status. (C) Box plot depicting the relative abundance of circulating T cell subtypes at baseline according to AE status. Box plots show the median (center line), interquartile range (box), and whiskers extending to 1.5 times the interquartile range. Significance was determined by two-tailed Wilcoxon test.

### SUPPLEMENTAL TABLES

**Supplemental Table S1.** Baseline Characteristics for Patients Enrolled in Phase II Clinical Trial for treatment of metastatic uveal melanoma.
Abbreviations: N, number; LDH, Lactate Dehydrogenase; ULN, Upper Limit of Normal; PFS, Progression-Free Survival; PD, Progressive Disease.

| **Variable** | **Total patients** | |
| --- | --- | --- |
| | **N** | **%** |
| **Total** | 27 | 100.0 |
| **Liver involvement** | | |
| Liver only | 8 | 29.6 |
| Liver plus other sites | 17 | 63.0 |
| Other sites (no liver) | 2 | 7.4 |
| **LDH** | | |
| Normal | 24 | 88.9 |
| Elevated (>2xULN) | 3 | 11.1 |
| **Number of prior systemic treatments** | | |
| 0 | 21 | 77.8 |
| 1 | 5 | 18.5 |
| 3 | 1 | 3.7 |
| **PFS event** | | |
| No | 2 | 7.4 |
| Yes (PD/death) | 25 | 92.6 |
| **Vital status** | | |
| Alive | 7 | 25.9 |
| Dead | 20 | 74.1 |
| **Detailed Vital Status** | | |
| Alive/ no PD | 2 | 7.4 |
| PD/Alive at LFU | 5 | 18.5 |
| PD/Dead | 20 | 74.1 |

**Supplemental Table S2.** Summary of adverse events (AEs) and serious adverse events (SAEs) for enrolled patients (n = 27).

| | Number of Events | Number of Patients | % of Patients |
|---|---|---|---|
| **Total SAEs/AEs** | **263** | **27** | **100** |
| **SAEs, all grades** | **6** | **3** | **11.1** |
| Grade 2 | 2 | 1 | 3.7 |
| Grade 3 | 3 | 2 | 7.4 |
| Grade 4 | 1 | 1 | 3.7 |
| **AEs, all grades** | **257** | **27** | **100** |
| Grade 1 | 164 | 26 | 96.2 |
| Grade 2 | 81 | 22 | 81.5 |
| Grade 3 | 12 | 9 | 33.3 |
| | **Related to Treatment** | | |
| **Total SAEs/AEs** | **174** | **25** | **92.6** |
| **SAE Grade 3** | **1** | **1** | **3.7** |
| **AEs, all grades** | **173** | **25** | **92.6** |
| Grade 1 | 106 | 24 | 88.9 |
| Grade 2 | 57 | 18 | 66.7 |
| Grade 3 | 10 | 7 | 25.9 |
| | **Unrelated to Treatment** | | |
| **Total SAEs/AEs** | **89** | **22** | **81.5** |
| **SAEs, all grades** | **5** | **2** | **7.4** |
| Grade 2 | 2 | 1 | 3.7 |
| Grade 3 | 2 | 1 | 3.7 |
| Grade 4 | 1 | 1 | 3.7 |
| **AEs, all grades** | **84** | **22** | **81.5** |
| Grade 1 | 58 | 21 | 77.8 |
| Grade 2 | 24 | 11 | 40.7 |
| Grade 3 | 2 | 2 | 7.4 |

**Supplemental Table S3.** Summary of single-cell correlative samples collected from evaluable patients throughout the Phase II clinical trial (n = 26).

| Patient ID | Vital Status | Best RECIST Response | Response with SD Vital Subgroups | Circulating T-cells | | |
| --- | --- | --- | --- | --- | --- | --- |
| | | | | Baseline | Mid-Treatment | EOT |
| 1 | Dead | PD | PD | ✓ | - | ✓ |
| 2 | Dead | PD | PD | ✓ | - | Offstudy |
| 4 | Dead | PD | PD | ✓ | - | ✓ |
| 5 | Dead | PD | PD | ✓ | - | Offstudy |
| 6 | Dead | PD | PD | ✓ | - | ✓ |
| 8 | Dead | PD | PD | ✓ | - | Offstudy |
| 10 | Dead | PD | PD | ✓ | - | ✓ |
| 11 | Dead | PD | PD | ✓ | - | ✓ |
| 12 | Dead | PD | PD | ✓ | - | ✓ |
| 17 | Dead | PD | PD | ✓ | - | ✓ |
| 21 | Dead | PD | PD | ✓ | - | ✓ |
| 23 | Dead | PD | PD | ✓ | - | ✓ |
| 27 | Alive | PD | PD | ✓ | ✓ | ✓ |
| 7 | Dead | PR | PR | ✓ | - | ✓ |
| 13 | Dead | PR | PR | ✓ | - | ✓ |
| 14 | Alive | SD | LSD | ✓ | - | ✓ |
| 15 | Alive | SD | LSD | ✓ | - | ✓ |
| 18 | Alive | SD | LSD | ✓ | ✓ | ✓ |
| 24 | Dead | SD | LSD | ✓ | ✓ | ✓ |
| 26 | Alive | SD | LSD | ✓ | ✓ | ✓ |
| 9 | Dead | SD | SSD | ✓ | - | ✓ |
| 16 | Dead | SD | SSD | ✓ | - | Offstudy |
| 19 | Dead | SD | SSD | ✓ | - | ✓ |
| 20 | Dead | SD | SSD | ✓ | - | ✓ |
| 22 | Dead | SD | SSD | ✓ | - | ✓ |
| 25 | Alive | SD | SSD | ✓ | ✓ | ✓ |

**Supplemental Table S4.** Single-cell differential expression analysis comparing circulating T cell gene expression in EOT versus Baseline (EOT-vs-Baseline), Mid-treatment versus Baseline (Mid-vs-Baseline), and Mid-treatment versus EOT (EOT-vs-Mid) for each patient and cell type.
Abbreviations: End-of-treatment, EOT; Mid-treatment, Mid; Progressive disease, PD; Stable Disease, SD; Partial Response, PR; pct_1/2, percentage in group1/2; avg_log2FC, average log2 fold change; vs, versus.

**Supplemental Table S5.** Pseudobulk single-cell differential expression analysis comparing circulating T cell gene expression in EOT versus baseline, Mid-treatment versus baseline, and EOT versus Mid-treatment for all samples and by response cohorts (PD, SD, or PR). In addition to raw and adjusted *P* values, data includes the baseMean (mean normalized expression across all samples), log2FoldChange (log-transformed fold change between comparison groups), lfcSE (standard error of the $\log_2$ fold change estimate), and stat (the statistical test value for differential expression).
Abbreviations: End-of-treatment, EOT; Mid-treatment, Mid; Progressive disease, PD; Stable Disease, SD; Partial Response, PR; pct_1/2, percentage in group1/2; avg_log2FC, average log2 fold change; vs, versus.

**Supplemental Table S6.** Sample results for T cell clonality and diversity metrics calculated from bulk VDJ sequencing of the T cell receptor (TCR) alpha, beta, gamma, and delta chains. Table includes metrics including clonality, richness, and Shannon, Simpson’s, and Inverse Simpson’s Diversity Indexes (indicated by Shannon, Simpson, and InverseSimpson columns, respectively) for each sample and each TCR chain.
Abbreviations: T cell Receptor, TCR; End-of-treatment, EOT; Mid-treatment, Mid; Progressive disease, PD; Stable Disease, SD; Partial Response, PR; pct_1/2, percentage in group1/2; avg_log2FC, average log2 fold change; vs, versus.

**Supplemental Table S7.** Analysis results for comparison of bulk TCR clonality and diversity metrics by timepoints across response cohorts (PD, SD, or PR). For each group, the table includes the mean (meanGroup1/2), standard deviation (stdDevGroup1/2), and sample count (nGroup1/2) for each group. The method column denotes the type of two-tailed Wilcoxon test utilized, while the Paired column denotes whether the analysis was conducted as a paired test (when equal to TRUE).
Abbreviations: T cell Receptor, TCR; End-of-treatment, EOT; Mid-treatment, Mid; Progressive disease, PD; Stable Disease, SD; Partial Response, PR; vs, versus.

**Supplemental Table S8.** Single-cell differential expression analysis comparing the gene expression profiles for anti-melanoma (AntiMel) and anti-viral (AntiViral) circulating cytotoxic T cells, based on epitope specification predictions by TCRGP. Intra- and inter-comparisons between AntiMel and AntiViral cytotoxic T cells were conducted at various timepoints (EOT vs baseline) for the entire cohort and by response cohorts (PD, SD, or PR).
Abbreviations: End-of-treatment, EOT; Progressive disease, PD; Stable Disease, SD; Partial Response, PR; pct_1/2, percentage in group1/2; avg_log2FC, average log2 fold change; vs, versus.

**Supplemental Table S9.** Sample results for B cell clonality and diversity metrics calculated from bulk VDJ sequencing of the B cell receptor (BCR) alpha, beta, gamma, and delta chains. Table includes metrics including clonality, richness, and Shannon Diversity Indexes (indicated by column Shannon) for each sample and each TCR chain. Abbreviations: B cell Receptor, BCR; End-of-treatment, EOT; Mid-treatment, Mid; Progressive disease, PD; Stable Disease, SD; Partial Response, PR; pct_1/2, percentage in group1/2; avg_log2FC, average log2 fold change; vs, versus.

**Supplemental Table S10.** Analysis results for comparison of bulk BCR clonality and diversity metrics by timepoints across response cohorts (PD, SD, or PR). For each group, the table includes the mean (meanGroup1/2), standard deviation (stdDevGroup1/2), and sample count (nGroup1/2) for each group. The method column denotes the type of two-tailed Wilcoxon test utilized, while the Paired column denotes whether the analysis was conducted as a paired test (when equal to TRUE). Abbreviations: B cell Receptor, BCR; End-of-treatment, EOT; Mid-treatment, Mid; Progressive disease, PD; Stable Disease, SD; Partial Response, PR; vs, versus.

**Supplemental Table S11.** Details on 6 SAEs and 12 AEs of grade 3 or greater.
Abbreviations: Serious Adverse Events, SAEs; Adverse Events, AEs; Grade2/3/4, G2/3/4; AE Number, aeno; System Organ Classes, SOCs.

| SOCs (Meddra_Category) | Preferred Term (Meddra_Short_Name) | Type | Grade | Attribution | Subject | AE_Start_Date | AE_End_Date | aeno |
|---|---|---|---|---|---|---|---|---|
| **6 SAEs (2 G2, 3 G3 and 1 G4)** | | | | | | | | |
| Metabolism and nutrition disorders | Hyponatremia | SAE | 4 | Unrelated | **3** | 12/11/2020 | 12/15/2020 | 10 |
| General disorders and administration site conditions | Edema limbs | SAE | 2 | Unrelated | **3** | 12/21/2020 | 12/29/2020 | 11 |
| General disorders and administration site conditions | Edema limbs | SAE | 2 | Unrelated | **3** | 12/6/2020 | 12/8/2020 | 12 |
| Vascular disorders | Hypotension | SAE | 3 | Unrelated | **9** | 1/3/2022 | 1/20/2022 | 11 |
| Gastrointestinal disorders | Upper gastrointestinal hemorrhage | SAE | 3 | Unrelated | **9** | 1/3/2022 | 1/20/2022 | 10 |
| Respiratory, thoracic and mediastinal disorders | Pleural effusion | SAE | 3 | Related | **13** | 9/5/2022 | 9/13/2022 | 31 |
| **12 AEs of grade 3** | | | | | | | | |
| Investigations | Lipase increased | AE | 3 | Definite | **1** | 12/28/2020 | 1/4/2021 | 13 |
| Metabolism and nutrition disorders | Hyperglycemia | AE | 3 | Definite | **2** | 2/1/2021 | 2/3/2021 | 8 |
| Blood and lymphatic system disorders | Leukocytosis | AE | 3 | Unrelated | **3** | 12/9/2020 | 1/4/2021 | 9 |
| Gastrointestinal disorders | Diarrhea | AE | 3 | Definite | **9** | 10/13/2021 | 10/13/2021 | 9 |
| Investigations | Serum amylase increased | AE | 3 | Unrelated | **12** | 8/30/2021 | 9/7/2021 | 2 |
| General disorders and administration site conditions | Fatigue | AE | 3 | Definite | **13** | 9/15/2022 | - | 30 |
| Investigations | Lipase increased | AE | 3 | Definite | **20** | 8/8/2022 | 9/6/2022 | 12 |
| Investigations | Alkaline phosphatase increased | AE | 3 | Definite | **23** | 2/9/2023 | - | 8 |
| Investigations | Alanine aminotransferase increased | AE | 3 | Definite | **26** | 3/23/2023 | 3/27/2023 | 19 |
| Investigations | Alanine aminotransferase increased | AE | 3 | Definite | **26** | 5/4/2023 | 5/7/2023 | 20 |
| Investigations | Alanine aminotransferase increased | AE | 3 | Definite | **26** | 6/29/2023 | 7/5/2023 | 21 |
| Investigations | Alanine aminotransferase increased | AE | 3 | Definite | **26** | 8/17/2023 | 8/20/2023 | 22 |

**Supplemental Table S12.** AEs, excluding SAEs, that occurred in 2 or more patients (>5% of patients) with tables separated by “All Treatment Attributions,” “Related to Treatment,” and “Unrelated to Treatment”.

Abbreviations: Serious Adverse Events, (SAEs); Adverse Events, (AEs); Grade2/3/4, G2/3/4; AE Number, aeno; System Organ Classes, SOCs.

| **All Treatment Attributions** | | ***All Grades*** | | | **G1** | | | **G2** | | | **G3** | | |
|---|---|---|---|---|---|---|---|---|---|---|---|---|---|
| **MedDRA System Organ Class (SOC)** | **Preferred Term (PT)** | **Events** | **Patients** | **%** | **Events** | **Patients** | **%** | **Events** | **Patients** | **%** | **Events** | **Patients** | **%** |
| | **OVERALL** | **257** | **27** | **100** | **164** | **26** | **96.3** | **81** | **22** | **81.5** | **12** | **9** | **33.3** |
| General disorders and administration site conditions | Fatigue | 23 | 15 | 55.6 | 14 | 13 | 48.1 | 8 | 7 | 25.9 | 1 | 1 | 3.7 |
| Investigations | Alanine aminotransferase increased | 32 | 13 | 48.1 | 19 | 13 | 48.1 | 9 | 5 | 18.5 | 4 | 1 | 3.7 |
| Investigations | Aspartate aminotransferase increased | 21 | 13 | 48.1 | 18 | 11 | 40.7 | 3 | 3 | 11.1 | - | - | - |
| Investigations | Blood lactate dehydrogenase increased | 10 | 9 | 33.3 | 10 | 9 | 33.3 | - | - | - | - | - | - |
| Investigations | Creatinine increased | 10 | 8 | 29.6 | 8 | 7 | 25.9 | 2 | 2 | 7.4 | - | - | - |
| Musculoskeletal and connective tissue disorders | Arthralgia | 10 | 7 | 25.9 | 5 | 5 | 18.5 | 5 | 4 | 14.8 | - | - | - |
| Investigations | Alkaline phosphatase increased | 9 | 7 | 25.9 | 4 | 4 | 14.8 | 4 | 4 | 14.8 | 1 | 1 | 3.7 |
| Endocrine disorders | Hypothyroidism | 7 | 7 | 25.9 | 1 | 1 | 3.7 | 6 | 6 | 22.2 | - | - | - |
| Gastrointestinal disorders | Nausea | 7 | 7 | 25.9 | 6 | 6 | 22.2 | 1 | 1 | 3.7 | - | - | - |
| Investigations | Lipase increased | 9 | 5 | 18.5 | 5 | 4 | 14.8 | 2 | 1 | 3.7 | 2 | 2 | 7.4 |
| Musculoskeletal and connective tissue disorders | Myalgia | 8 | 4 | 14.8 | 4 | 3 | 11.1 | 4 | 4 | 14.8 | - | - | - |
| Gastrointestinal disorders | Dry mouth | 7 | 4 | 14.8 | 5 | 4 | 14.8 | 2 | 2 | 7.4 | - | - | - |
| Investigations | Serum amylase increased | 7 | 4 | 14.8 | 4 | 3 | 11.1 | 2 | 2 | 7.4 | 1 | 1 | 3.7 |
| Respiratory, thoracic and mediastinal disorders | Dyspnea | 5 | 4 | 14.8 | 2 | 2 | 7.4 | 3 | 3 | 11.1 | - | - | - |
| Skin and subcutaneous tissue disorders | Rash maculo-papular | 5 | 4 | 14.8 | 4 | 4 | 14.8 | 1 | 1 | 3.7 | - | - | - |
| Blood and lymphatic system disorders | Anemia | 4 | 4 | 14.8 | 3 | 3 | 11.1 | 1 | 1 | 3.7 | - | - | - |
| Investigations | Weight loss | 4 | 4 | 14.8 | 4 | 4 | 14.8 | - | - | - | - | - | - |
| Gastrointestinal disorders | Diarrhea | 4 | 3 | 11.1 | 2 | 2 | 7.4 | 1 | 1 | 3.7 | 1 | 1 | 3.7 |
| Nervous system disorders | Dizziness | 4 | 3 | 11.1 | 2 | 2 | 7.4 | 2 | 2 | 7.4 | - | - | - |
| Endocrine disorders | Hyperthyroidism | 3 | 3 | 11.1 | 2 | 2 | 7.4 | 1 | 1 | 3.7 | - | - | - |
| General disorders and administration site conditions | Fever | 3 | 3 | 11.1 | 1 | 1 | 3.7 | 2 | 2 | 7.4 | - | - | - |
| Investigations | Blood bilirubin increased | 3 | 3 | 11.1 | 3 | 3 | 11.1 | - | - | - | - | - | - |
| Metabolism and nutrition disorders | Hypoalbuminemia | 3 | 3 | 11.1 | 3 | 3 | 11.1 | - | - | - | - | - | - |
| Endocrine disorders | Adrenal insufficiency | 2 | 2 | 7.4 | - | - | - | 2 | 2 | 7.4 | - | - | - |
| Gastrointestinal disorders | Abdominal pain | 2 | 2 | 7.4 | - | - | - | 2 | 2 | 7.4 | - | - | - |
| Gastrointestinal disorders | Vomiting | 2 | 2 | 7.4 | 1 | 1 | 3.7 | 1 | 1 | 3.7 | - | - | - |
| Infections and infestations | Sinusitis | 2 | 2 | 7.4 | - | - | - | 2 | 2 | 7.4 | - | - | - |
| Infections and infestations | Upper respiratory infection | 2 | 2 | 7.4 | - | - | - | 2 | 2 | 7.4 | - | - | - |
| Investigations | Thyroid stimulating hormone increased | 2 | 2 | 7.4 | 2 | 2 | 7.4 | - | - | - | - | - | - |

| | | | | | | | | | | | | | |
|---|---|---|---|---|---|---|---|---|---|---|---|---|---|
| Metabolism and nutrition disorders | Hyperglycemia | 2 | 2 | 7.4 | 1 | 1 | 3.7 | - | - | - | 1 | 1 | 3.7 |
| Musculoskeletal and connective tissue disorders | Back pain | 2 | 2 | 7.4 | 1 | 1 | 3.7 | 1 | 1 | 3.7 | - | - | - |
| Nervous system disorders | Headache | 2 | 2 | 7.4 | 1 | 1 | 3.7 | 1 | 1 | 3.7 | - | - | - |
| Respiratory, thoracic and mediastinal disorders | Cough | 2 | 2 | 7.4 | 1 | 1 | 3.7 | 1 | 1 | 3.7 | - | - | - |
| Skin and subcutaneous tissue disorders | Alopecia | 2 | 2 | 7.4 | 2 | 2 | 7.4 | - | - | - | - | - | - |
| Skin and subcutaneous tissue disorders | Pruritus | 2 | 2 | 7.4 | 1 | 1 | 3.7 | 1 | 1 | 3.7 | - | - | - |
| ***Related to Treatment*** | | ***All Grades*** | | | **G1** | | | **G2** | | | **G3** | | |
| **MedDRA System Organ Class (SOC)** | **MedDRA Preferred Term (PT)** | **Events** | **Patients** | **%** | **Events** | **Patients** | **%** | **Events** | **Patients** | **%** | **Events** | **Patients** | **%** |
| | **OVERALL** | **173** | **25** | **92.6** | **106** | **24** | **88.9** | **57** | **18** | **66.7** | **10** | **7** | **25.9** |
| General disorders and administration site conditions | Fatigue | 22 | 15 | 55.6 | 14 | 13 | 48.1 | 7 | 6 | 22.2 | 1 | 1 | 3.7 |
| Investigations | Alanine aminotransferase increased | 29 | 11 | 40.7 | 16 | 11 | 40.7 | 9 | 5 | 18.5 | 4 | 1 | 3.7 |
| Investigations | Aspartate aminotransferase increased | 16 | 8 | 29.6 | 14 | 7 | 25.9 | 2 | 2 | 7.4 | - | - | - |
| Musculoskeletal and connective tissue disorders | Arthralgia | 10 | 7 | 25.9 | 5 | 5 | 18.5 | 5 | 4 | 14.8 | - | - | - |
| Endocrine disorders | Hypothyroidism | 7 | 7 | 25.9 | 1 | 1 | 3.7 | 6 | 6 | 22.2 | - | - | - |
| Investigations | Creatinine increased | 7 | 6 | 22.2 | 5 | 5 | 18.5 | 2 | 2 | 7.4 | - | - | - |
| Investigations | Lipase increased | 8 | 4 | 14.8 | 4 | 3 | 11.1 | 2 | 1 | 3.7 | 2 | 2 | 7.4 |
| Musculoskeletal and connective tissue disorders | Myalgia | 8 | 4 | 14.8 | 4 | 3 | 11.1 | 4 | 4 | 14.8 | - | - | - |
| Gastrointestinal disorders | Dry mouth | 6 | 4 | 14.8 | 5 | 4 | 14.8 | 1 | 1 | 3.7 | - | - | - |
| Skin and subcutaneous tissue disorders | Rash maculo-papular | 5 | 4 | 14.8 | 4 | 4 | 14.8 | 1 | 1 | 3.7 | - | - | - |
| Gastrointestinal disorders | Nausea | 4 | 4 | 14.8 | 4 | 4 | 14.8 | - | - | - | - | - | - |
| Investigations | Serum amylase increased | 6 | 3 | 11.1 | 4 | 3 | 11.1 | 2 | 2 | 7.4 | - | - | - |
| Investigations | Alkaline phosphatase increased | 4 | 3 | 11.1 | 2 | 2 | 7.4 | 1 | 1 | 3.7 | 1 | 1 | 3.7 |
| Respiratory, thoracic and mediastinal disorders | Dyspnea | 4 | 3 | 11.1 | 2 | 2 | 7.4 | 2 | 2 | 7.4 | - | - | - |
| Gastrointestinal disorders | Diarrhea | 4 | 3 | 11.1 | 2 | 2 | 7.4 | 1 | 1 | 3.7 | 1 | 1 | 3.7 |
| Endocrine disorders | Hyperthyroidism | 3 | 3 | 11.1 | 2 | 2 | 7.4 | 1 | 1 | 3.7 | - | - | - |
| Investigations | Weight loss | 2 | 2 | 7.4 | 2 | 2 | 7.4 | - | - | - | - | - | - |
| General disorders and administration site conditions | Fever | 2 | 2 | 7.4 | - | - | - | 2 | 2 | 7.4 | - | - | - |
| Endocrine disorders | Adrenal insufficiency | 2 | 2 | 7.4 | - | - | - | 2 | 2 | 7.4 | - | - | - |
| Gastrointestinal disorders | Vomiting | 2 | 2 | 7.4 | 1 | 1 | 3.7 | 1 | 1 | 3.7 | - | - | - |
| Investigations | Thyroid stimulating hormone increased | 2 | 2 | 7.4 | 2 | 2 | 7.4 | - | - | - | - | - | - |
| Skin and subcutaneous tissue disorders | Alopecia | 2 | 2 | 7.4 | 2 | 2 | 7.4 | - | - | - | - | - | - |
| Skin and subcutaneous tissue disorders | Pruritus | 2 | 2 | 7.4 | 1 | 1 | 3.7 | 1 | 1 | 3.7 | - | - | - |
| **Unrelated to Treatment** | | ***All Grades*** | | | **G1** | | | **G2** | | | **G3** | | |
| **MedDRA System Organ Class (SOC)** | **Preferred Term (PT)** | **Events** | **Patients** | **%** | **Events** | **Patients** | **%** | **Events** | **Patients** | **%** | **Events** | **Patients** | **%** |
| | **OVERALL** | **84** | **22** | **81.5** | **58** | **21** | **77.8** | **24** | **11** | **40.7** | **2** | **2** | **7.4** |
| Investigations | Blood lactate dehydrogenase increased | 10 | 9 | 33.3 | 10 | 9 | 33.3 | - | - | - | - | - | - |
| Investigations | Aspartate aminotransferase increased | 5 | 5 | 18.5 | 4 | 4 | 14.8 | 1 | 1 | 3.7 | - | - | - |
| Investigations | Alkaline phosphatase increased | 5 | 4 | 14.8 | 2 | 2 | 7.4 | 3 | 3 | 11.1 | - | - | - |

| | | | | | | | | | | | | | |
|---|---|---|---|---|---|---|---|---|---|---|---|---|---|
| Blood and lymphatic system disorders | Anemia | 4 | 4 | 14.8 | 3 | 3 | 11.1 | 1 | 1 | 3.7 | - | - | - |
| Investigations | Alanine aminotransferase increased | 3 | 3 | 11.1 | 3 | 3 | 11.1 | - | - | - | - | - | - |
| Investigations | Creatinine increased | 3 | 3 | 11.1 | 3 | 3 | 11.1 | - | - | - | - | - | - |
| Gastrointestinal disorders | Nausea | 3 | 3 | 11.1 | 2 | 2 | 7.4 | 1 | 1 | 3.7 | - | - | - |
| Metabolism and nutrition disorders | Hypoalbuminemia | 3 | 3 | 11.1 | 3 | 3 | 11.1 | - | - | - | - | - | - |
| Nervous system disorders | Dizziness | 3 | 2 | 7.4 | 2 | 2 | 7.4 | 1 | 1 | 3.7 | - | - | - |
| Investigations | Weight loss | 2 | 2 | 7.4 | 2 | 2 | 7.4 | - | - | - | - | - | - |
| Investigations | Blood bilirubin increased | 2 | 2 | 7.4 | 2 | 2 | 7.4 | - | - | - | - | - | - |
| Gastrointestinal disorders | Abdominal pain | 2 | 2 | 7.4 | - | - | - | 2 | 2 | 7.4 | - | - | - |
| Infections and infestations | Sinusitis | 2 | 2 | 7.4 | - | - | - | 2 | 2 | 7.4 | - | - | - |
| Infections and infestations | Upper respiratory infection | 2 | 2 | 7.4 | - | - | - | 2 | 2 | 7.4 | - | - | - |
| Nervous system disorders | Headache | 2 | 2 | 7.4 | 1 | 1 | 3.7 | 1 | 1 | 3.7 | - | - | - |
| Respiratory, thoracic and mediastinal disorders | Cough | 2 | 2 | 7.4 | 1 | 1 | 3.7 | 1 | 1 | 3.7 | - | - | - |

**Supplemental Table S13.** Pseudobulk single-cell differential expression analysis comparing circulating T cell gene expression for patients with grade 3 AEs compared to those who did not develop grade 3 AEs, with comparisons stratified by timepoints (EOT or baseline). In addition to raw and adjusted *P* value, data includes the baseMean (mean normalized expression across all samples), log2FoldChange (log-transformed fold change between comparison groups), lfcSE (standard error of the $\log_2$ fold change estimate), and stat (the statistical test value for differential expression).
Abbreviations: Adverse Events, AEs; End-of-treatment, EOT; Progressive disease, PD; Stable Disease, SD; Partial Response, PR; pct_1/2, percentage in group1/2; avg_log2FC, average log2 fold change; vs, versus.

**Supplemental Table S14**. Results from univariate Cox proportional hazards regression models for progression-free survival (PFS) and for overall survival (OS) endpoints using baseline immune features, including clonality and richness of T cell receptor and B cell receptor chains, abundance of T cell subtypes, and fractions of *LAG3*-positive or *PD-1*-positive T cells measured at pre-treatment baseline. Parameters used for modeling indicated by the description column. Results include hazard ratio (HR), lower and upper boundaries of 95% confidence interval (lower95, upper95, respectively). number of patients included for each analysis is indicated (n), along with the count of events and both raw and false discovery rate (FDR)-correct *P* values.
